# Analgesia by Na_V_1.8 inhibition is modality-specific - a randomized placebo-controlled crossover microdosing trial

**DOI:** 10.64898/2026.12.13.26369819

**Authors:** Felix J. Resch, Timothaeus Franke, Sibylle Pramhas, Sabine Sator, Stefan Heber, Michael J.M. Fischer

**Author notes:** Corresponding author: Univ.-Prof. Dr. med. Michael J.M. Fischer, Institute of Physiology, Medical University of Vienna, Schwarzspanierstrasse 17, Vienna, Austria. joint last authors (Stefan Heber, Michael J.M. Fischer).

## Abstract

Voltage-gated sodium channels provide the basis of electrical excitability. The preferential expression of Na_V_1.8 in the peripheral nervous system has rendered this as a potential analgesic target, and suzetrigine was the first Na_V_1.8-selective inhibitor being approved for treatment of moderate to severe acute pain. However, Na_V_1.8 is differentially expressed in peripheral nerve fiber types. This randomized placebo-controlled crossover microdosing trial included 66 healthy subjects and addressed whether pain reduction by suzetrigine is modality-specific in humans. In particular, pain induced by electrical, mechanical, capsaicin, acid, heat, and cold stimulation was assessed. Compared to controls, suzetrigine did not reduce electrically induced pain, the pain induced by cold was estimated at 57% of the control. In the order of increasing pain reduction, suzetrigine reduced pain induced by capsaicin to 54%, by heat to 51%, by mechanical stimulation to 50% and by acid to 33% of the controls. Exploratory analysis showed a biologically relevant shift in the threshold for acid (–0.5 pH units), heat (+1.5°C) and cold (–2.2°C). In addition to Na_V_1.8 expression, a differential effect on action-potential frequency and count are likely to explain the results. The observed strong modality-specificity may allow to predict efficacy based on clinical symptoms.

**Graphical abstract:** Pain reduction by Na**_V_**1.8 inhibition in six modalities to generate pain with estimate and confidence interval.

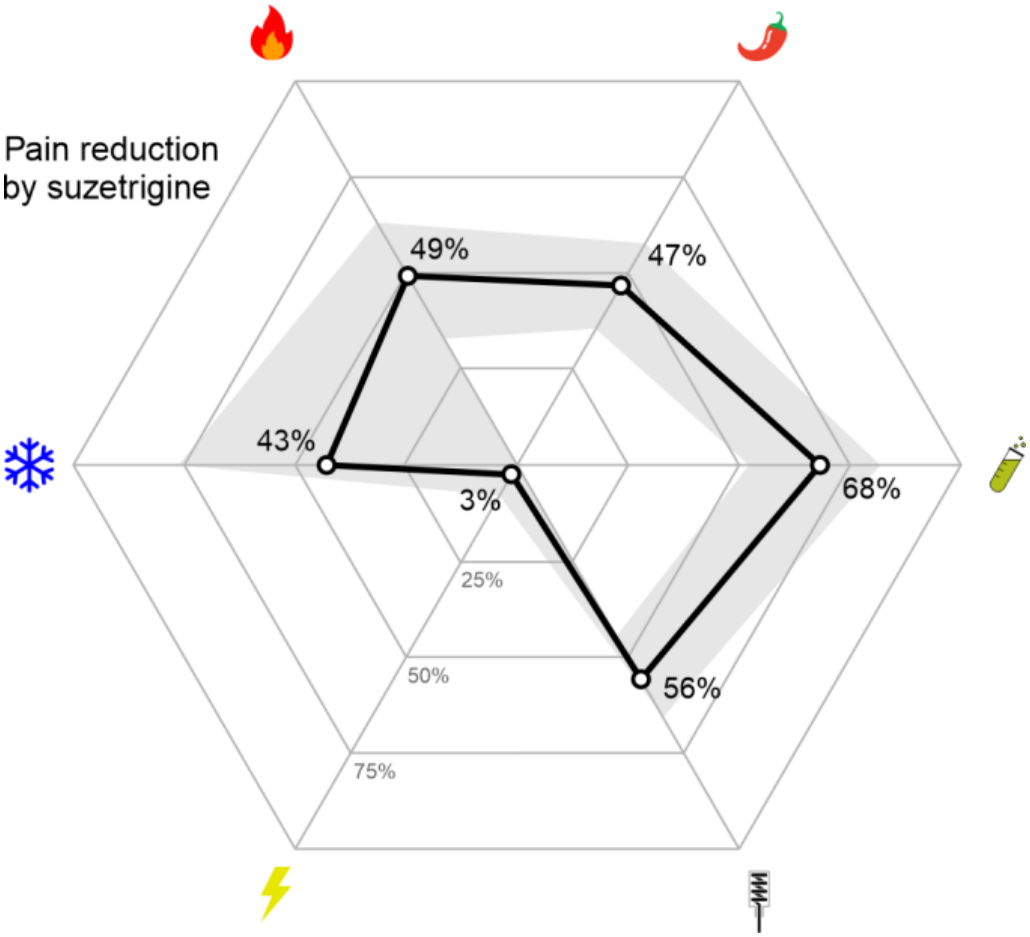

## Introduction

Voltage-gated sodium channels, which provide the very basis of electrical excitability of cells, are differentially expressed throughout the body. Thus, systemic, non-selective inhibition of sodium channels with a core function in heart and skeletal muscle and brain results in typically undesired effects. Being preferentially expressed in the peripheral nervous system, Na_V_1.7, Na_V_1.8 and Na_V_1.9 are considered ‘peripheral sodium channels’ and are therefore targets for pain relief ^1^.

Na_V_1.8 was exclusively found in peripheral sensory neurons ^2–4^. Peripheral sodium channels differentially contribute to the action potential. Functionally, Na_V_1.8 is the main contributor to the sharp rising phase, also in nociceptive neurons, where it carries the majority of the inward current ^5^. Compared with most other sodium channels, Na_V_1.8 requires a more positive voltage for activation and fast inactivation ^3,5^, has rather slow kinetics ^6^ and there is a rapid recovery from fast inactivation ^7^. During sustained or repetitive depolarization, a fraction of Na_V_1.8 channels undergo use-dependent slow inactivation, which contributes to adaptation during prolonged firing ^7^. Together, these properties allow Na_V_1.8 to remain available at relatively depolarized membrane potentials and support robust repetitive action potential firing in nociceptive dorsal root ganglion (DRG) neurons ^5^. With the initial electrophysiological properties being established in rodent preparations, subsequent characterization of human Na_V_1.8 revealed even slower inactivation kinetics and larger persistent and ramp currents than rodent Na_V_1.8, properties that can promote broader action potentials and enhanced repetitive firing ^8^. For Na_V_1.8 knockout animals mixed results were reported, with both positive and negative findings for mechanical, heat and cold behavioral testing ^9^. Na_V_1.8 deletion reduces capsaicin-evoked visceral pain and referred hyperalgesia ^10^. Electrically evoked responses are less clearly impaired and may be partly compensated by other sodium currents in constitutive knockout animals ^2,11^.

Na_V_1.8 can be inhibited by suzetrigine, an at least 30.000-fold subtype-selective Na_V_1.8 inhibitor ^12^. It is efficacious in postoperative pain ^12,13^. This resulted in a Fast Track and Breakthrough Therapy designation from the United States Food and Drug Administration and market approval in January 2025 for treatment of moderate to severe acute pain. Despite growing interest in selectively targeting sodium channels for pain relief, it is an open question whether the pain-reducing effects of Na_V_1.8 inhibition in humans are modality-specific. To this end, four human pain models established in the past years ^14–17^ and two newly set-up models were used to address this question.

The objective of this randomized, placebo-controlled, crossover microdosing trial was to investigate whether pain reduction by Na_V_1.8 inhibition is modality-specific in humans. In particular, pain modalities included electrical, mechanical, capsaicin, acid, heat, and cold stimulation.

## Methods

### Ethics information

The Research Ethics Committee of the Medical University of Vienna gave ethical approval on 16^th^ of March 2026 (vote 1933/2025). Following comprehensive instruction regarding the nature, significance, impact and risks of this study, the subjects provided written consent to participate. In addition, the participants received a written information sheet in comprehensible language, explaining the nature and purpose of the study and its procedures. The participants were informed that they could withdraw their consent at any time without providing reasons. In female subjects, a pregnancy was excluded by a test prior to any study-related intervention. Participants had insurance for participation. Completion of the study visit was financially compensated as approved by the ethical committee. To comply with data protection laws, no protected information was digitized. Each participant is represented by a sequential number in all electronic records. The study was conducted in concordance with the principles of the ‘Declaration of Helsinki’ (as amended at the 64th WMA General Assembly, Fortaleza, Brazil, 2013) and with the laws and regulations of Austria. Only appropriately trained personnel were involved in the study. Before inclusion of the first subject, the study was registered on www.clinicaltrials.gov (NCT07511400) on 28^th^ of March 2026. The study was carried out between 21^st^ of April and 9^th^ of June 2026 at the Medical University of Vienna, Vienna, Austria.

This study employed six human pain models, four performed as previously established ^14–17^, two optimized for the present study. Three of these are injection pain models, where the controlled noxious stimulus and a substance of interest are delivered to the same skin site from the same needle tip. This allows to assess whether the locally administered substance modifies the pain response. By confining an active substance to the small area around the injection site, systemic redistribution is negligible, and different experimental conditions can be tested at separate skin sites within a single experimental session on the same subject.

### Applied solutions and substances

A buffered solution mimicking extracellular fluid adapted from Bretag ^18^ was used for all injections. It contained (in mmol/l) NaCl 113.8, KCl 3.5, Na_2_HPO_4_ 1.7, MgSO_2_ 0.7, sodium gluconate 9.6, glucose 5.0, sucrose 7.6, CaCl_2_ 1.5 and histidine 22.0, dissolved in ddH_2_O (Milli-Q system, Millipore, Burlington, MA, USA). The solution was freshly prepared, adjusted to pH 7.4 or 5.0 (Biotrode, 913 pH Meter, Metrohm, Herisau, Switzerland) and sterile filtered using a 0.2 µm filter (Steritop^TM^, Merck, Darmstadt, Germany). After addition of the respective substances, solutions had a final DMSO concentration of 0.21%, were aliquoted for all subjects and stored at –20°C until use. Substances were stored before use for 2–7 weeks. For the electrical-, mechanical- and capsaicin pain models, solutions were stored in 2 ml glass screw top vials with pierceable caps (polytetrafluorethylen/silicon, Agilent, Santa Clara, CA, USA). For the acid-, heat- and cold pain models, solutions were stored in 12 ml glass screw top vials with pierceable caps (ND20, Butyl/PTFE, DWK Life Sciences, Wertheim, Germany). Final solutions did not contain detectable levels of endotoxin, quantified by the Limulus test according to the ICH guideline Q4B of the European Medicines Agency.

Suzetrigine is a subtype-selective Na_V_1.8 inhibitor with an IC_50_ of 0.7 nM on human sensory neurons ^12^. An average plasma concentration of 1.05 µM was reported in the two phase III clinical trials ^13^. Based on this, a concentration of 1.0 µM was chosen for the study, which is still fully specific for Na_V_1.8. Even assuming an about 6-fold local dilution in the skin upon injection ^17^, using a concentration of 1.0 µM still results in an almost complete inhibition of Na_V_1.8. Suzetrigine was provided by Targetmol (Cas No. 2649467-58-1, Batch No. 240030, purity 99.3%) and stored at –20°C as a stock solution (10 mM in DMSO). Injection solutions were prepared from this stock by dilution to the final target concentration. In order to compensate for adsorption of suzetrigine to the plastic tubing used in the acid-, heat- and cold pain models, the needle outflow from a regular protocol was collected, respectively, and analyzed by high-performance liquid chromatography (HPLC). Suzetrigine was quantified using RP-C18 columns (150 × 3.0 mm, 2.6 μm; Kinetex, Phenomenex, Torrance, CA, USA), in a Dionex Ultimate 3000 UHPLC (ThermoFisher, Waltham, MA, USA) using the Chromeleon software (version 7.3.2). The mobile phase was a gradient from solvent A (water with 0.1% trifluoroacetic acid) towards solvent B (10% water, 0.1% trifluoroacetic acid, 90% acetonitrile) with a flow rate of 0.4 mL/minute. The gradient started at 95% A/5% B and was linearly raised to 80% B over a period of 25 minutes. Absorbance was monitored at 280 nm. Results indicated a substance loss of approximately 50%, 57% and 40% for the acid-, heat- and cold pain models, which was compensated for by adjusting the suzetrigine concentrations of the respective prepared solutions. The HPLC-validated finally applied concentration was 94%, 94% and 98% of the target concentration of 1.0 µM for the three models, respectively. In our study, six intradermal injections of suzetrigine resulted in a total dose of 1.5 µg per subject, which is ∼1/33000 of a single therapeutic dose of 50 mg.

Capsaicin occurs naturally and is the main substance responsible for spiciness of food. As it triggers a painful burning sensation, intradermal capsaicin injection is an established experimental pain model, which has been used in at least 62 published studies ^19^. According to this review, “No serious adverse effects have been reported so far”. At the concentration used (0.5 µM), capsaicin is a specific activator of the TRPV1 ion channel with an EC50 ∼ 65 nM on hTRPV1 ^20^. Capsaicin was provided by Targetmol (Cas No. 404-86-4, Batch No. 251826, purity 99.9%) and stored at –20°C as a stock solution (5 mM in DMSO). Injection solutions were prepared from this stock by dilution to the final target concentration. In our study, four intradermal injections of capsaicin resulted in a total dose of 30 ng per subject.

Lidocaine is a non-selective Na_V_ inhibitor widely used as a local anesthetic. Depending on the channel subtype, the IC_50_ values on Na_V_ ion channels in peripheral nerves are in the range of 0.10–0.45 mM ^21^. Lidocaine was provided by Targetmol (Cas No. 137-58-6, Batch No. 158505, purity 100.0%) and stored at –20°C as a stock solution (1 M in DMSO). Injection solutions were prepared from this stock by dilution to the final target concentration. In our study, three intradermal injections of lidocaine resulted in a total dose of 117.2 µg per subject. This is ∼1/2500 of the maximum recommended single dose of 300 mg per injection used for infiltration anesthesia.

### Randomization and Blinding

The person preparing the substances randomly drew without replacement from all six sets of envelopes. All pain-inducing stimuli were applied with suzetrigine and in a control without suzetrigine. The electrical, mechanical and capsaicin-induced pain stimulus included in addition a test with injection of lidocaine as a positive control for pain inhibition. Thus, the experiments assessing these three stimuli consisted of three periods, the other ones (acid, heat, and cold) of two periods. There was a Williams design with balanced order within every stimulus type. For each of the six stimuli, 6 envelopes were prepared, each containing one sequence. Of these, envelopes corresponding to stimuli with three periods contained the following sequences: 1-2-3, 2-3-1, 3-1-2, 3-2-1, 1-3-2, 2-1-3. Envelopes corresponding to stimuli with two periods contained three times each 1-2 and 2-1. Randomization was performed in blocks of 6 subjects. Familiarization injections were performed in an unblinded manner. Concerning the injected substances, the experimenter and the subjects were blinded. The independent laboratory member who prepared the solutions handed out the nature of the solutions after the experimental protocols were completed.

### Psychophysical experiments

All participants had a single visit at the Medical University of Vienna lasting approximately 90 minutes. This started with a screening investigation, including a pregnancy test for females. All subjects fulfilled the inclusion criteria and no exclusion criteria. For testing, subjects were seated comfortably opposite the experimenter. Testing alternated between left and right volar forearms. Suitable skin sites without nevi, scars, or superficial blood vessels were identified and marked, maintaining a distance of at least 3 cm from each other. Each site was disinfected before injection. All subjects completed the six pain models in the same fixed order (Figure 1).

**Figure 1.**
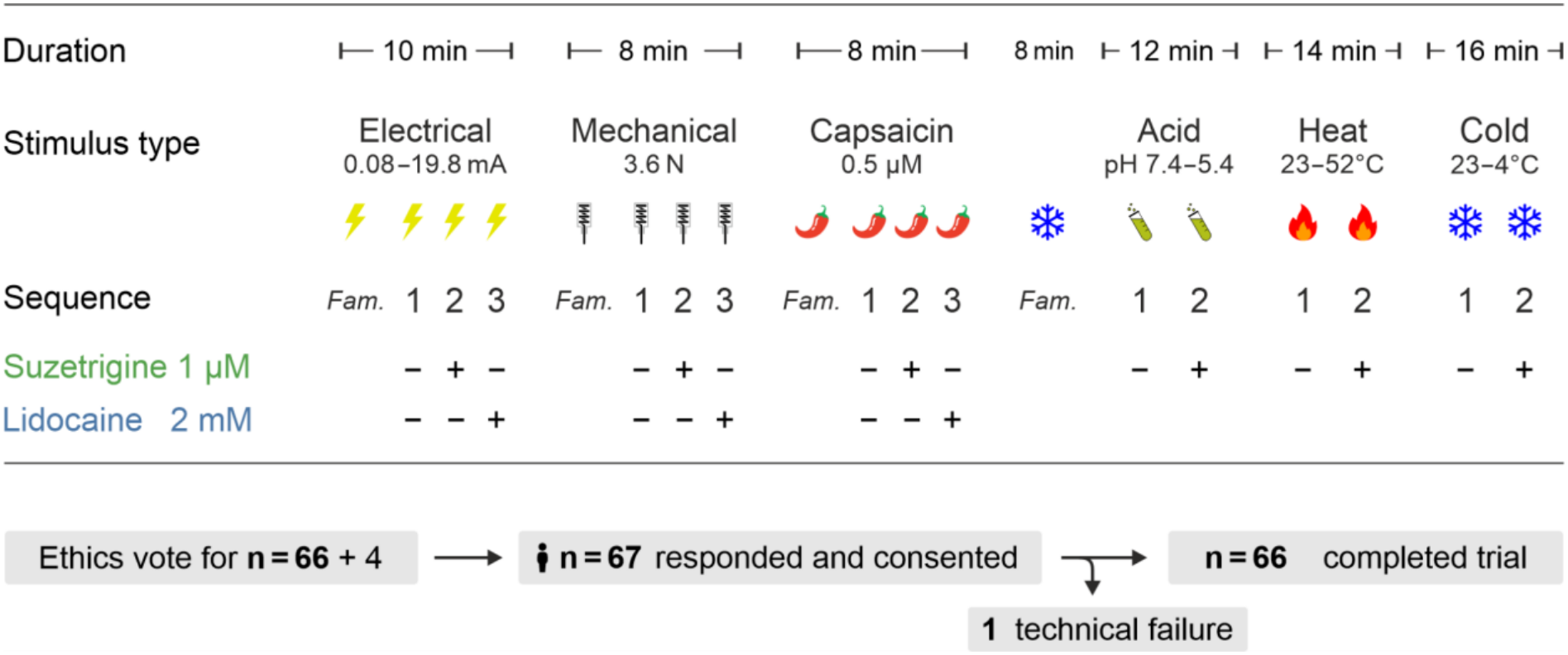
Study design. In a single visit, the six pain modalities were tested in the specified order on each subject. For all stimulus types, after an unblinded familiarization (*Fam.*), there was a full cross-over design, with a balanced order of tests with and without suzetrigine, and lidocaine as positive control for models where inhibition by lidocaine had not been demonstrated. A single cold injection served as familiarization to the acid-, heat- and cold protocols, all being similarly performed. In subjects, which rated zero throughout the familiarization cold injection, the testing of cold pain was omitted per protocol. Including consent and the initial instructions the visit lasted ∼90 minutes, or ∼74 minutes in case cold testing is omitted. The bottom part indicates the number of participants. There was a technical failure of a syringe pump for the first participant, thereafter the study was completed when the following 66 subjects completed the protocol.

Subjects were exposed to the electrical, mechanical and capsaicin stimulation once for familiarization before the respective blinded test stimuli. A cooled injection served for familiarization to the prolonged injection-based models (acid, heat and cold). Thereafter, one of the following injections was a control, the others contained suzetrigine or lidocaine. Within each pain model, the injections were administered in a double-blinded fashion. The subjects were asked to rate the perceived pain on a numerical scale from 0 to 100, whereby 0 represents no pain, and 100 represents the worst imaginable pain. The pain ratings were noted on paper by the experimenter. There was an at least one-minute break before testing the next skin site. At the end of the experiment, the subjects were observed by the experimenter for at least 15 minutes.

### Electrical pain model

The electrical stimulus was selected so that it preferentially stimulates small diameter fibers ^22^. A DS8R Biphasic Constant Current Stimulator (Digitimer Ltd, Welwyn Garden City, UK) delivered rectangular pulses by a customized A-BST-100 Bipolar Stimulating Electrode (iWorx Systems, Inc., Dover, NH, USA) with a 0.8 mm diameter cathode at the center of a surrounding circular anode (20 mm diameter). At 90 seconds after injection of 100 µl of solution (control or lidocaine or suzetrigine, 30G insulin syringe BD Micro-Fine™ 0.3 ml), the electrode was placed on the skin’s surface and kept in place by the experimenter. A train of 5 pulses was delivered at an interval of 16 ms, each pulse had a duration of

0.6 ms. The current of the first pulse train was 0.08 mA and increased about 1.29-fold for every further pulse train. The maximal current to be applied was limited to 19.8 mA, which is reached after 23 consecutive pulse trains. Every interstimulus interval was randomized to 4–7 s. The pulse timing and amplitude was controlled by two independent outputs from an Arduino UNO R2 (Arduino S.r.l., Monza, Italy), programmed with the Arduino IDE (version 2.3.8). The pulse-width modulated output was smoothed by an RC-lowpass to obtain a constant analog signal controlling the stimulus amplitude. For every pulse train the participant provided a pain rating (0–100) until a pain rating of at least 30 was reached.

### Mechanical pin prick pain model

Mechanical stimulation was performed using an established pin-prick device for screening of peripheral neuropathy (Neuropen, Owen Mumford Ltd, Chipping Norton, UK). The single-use tips have a standardized surface and a fixed force is delivered by a metal spring. For increasing the stimulus strength, the 0.39 N spring was replaced with a 3.65 N spring (VD-042H, Gutekunst Federn, Metzingen, Germany), which delivers a clearly painful but non-piercing stimulus. At 90 seconds after injection of 100 µl of solution (control or lidocaine or suzetrigine, 30G insulin syringe BD Micro-Fine™ 0.3 ml), the mechanical stimulus was applied 3 times consecutively and the participant provided a pain rating (0–100) for each of these.

### Capsaicin pain model

Similar to a previous study ^14^, 7.6 ng of capsaicin was injected intradermally into the volar forearm in a volume of 50 µl (corresponding to 0.5 µM in the injection solution). The subject was asked to provide a pain rating for the insertion of the 30G needle (BD Micro-Fine™ 0.3 ml, rating 0–100, i.e. insertion pain). After insertion pain had fully subsided, the capsaicin solution alone or supplemented with lidocaine or suzetrigine was injected. Injection took about 2 s, thereafter the cannula was removed and the subject rated the pain every 5 s until no pain was reported for a period of 30 s.

### Acid pain model

As previously described ^15^, a nonhazardous acidic stimulus was intradermally applied as a linear pH ramp. Before injection, 4 ml of pH 7.4 solution and 2 ml of pH 5.0 solution were loaded in 5 ml syringes and connected to extension lines (Injekt Luer Lock Solo and 50 cm Original Perfusor Line, both from B.Braun, Melsungen, Germany). The extension lines were connected to a 30G cannula by a 3-way stopcock (Sterican 0.30 x 12 mm and Discofix 3SC, both from B.Braun, Melsungen, Germany). The syringes were inserted into two pumps (PHM-220, Med Associates Inc., VT, USA), remotely controlled by LabVIEW (v19.0, Emerson Electric Company, Ferguson, MO). The pH 5.0 syringe was flushed until the fluid reached the cannula tip, followed by flushing the pH 7.4 syringe to the 1 ml mark. For pH measurements, the fluid of two runs was collected in fractions of 5 s each (i.e. 22 fractions for a 110 s protocol) and pH was measured at room temperature using a calibrated pH microelectrode (Biotrode, 913 pH Meter, Metrohm, Herisau, Switzerland). This procedure was repeated three times. Over a period of 110 s, the two programmable pumps nonlinearly (quartic function) adapt their injection rates to generate a linear decrease from a pH of 7.20 to a pH of 5.40 (–0.02 pH units per second, Figure S1A). The added injection rate from both pumps was at a constant 30 ml/h throughout the protocol, which resulted in a total volume of 917 µl administered per injection. The following applies to all three continuous injection pain models: The cannula was intradermally inserted and fixed with Leukoplast (BSN medical, Hamburg, Germany). Cannula insertion pain was rated and when it had fully subsided, the pump protocol and an analog stopwatch were started. Pain was rated every 5 s until the subject reported no pain for a period of 30 s.

### Heat pain model

A nonhazardous heat stimulus with linearly increasing temperature was applied intradermally as previously described ^17^. Before injection, 3 ml of solution was loaded in a 5 ml syringe and connected to a winged infusion set containing a 27G cannula (Injekt Luer Lock Solo and Venofix A 0.4 × 16 mm, 30 cm, both from B.Braun, Melsungen, Germany). The tubing was guided over a heat block (CAT Magnetic Hotplate Stirrer M23) set to 78°C, fitted with a 20 mm thick aluminum alloy block (5754 aluminum alloy, Metall Ehrnsberger, Teublitz-Münchshofen, Germany, 135 × 135 mm) on top (65°C surface temperature). The tubing was embedded into a 18.5 mm long U-shaped diagonal cutout in the block and covered by a custom-cut (175 × 21, 5 × 4,5 mm) rectangular copper cuboid. There was a distance of 80 mm between the end of the heat block and the needle tip. The syringe, inserted into a LabVIEW-controlled pump as described above, was flushed to the 1.5 ml mark. Injection rate was constant 13.5 ml/h for the first 50 s and then nonlinearly (quartic function) rising to 33.5 ml/h at the end of the 150 s protocol, delivering a total volume of 789 µl per injection. This led to a linear temperature increase in the range of 42–52°C (+0.13°C/s, Figure S1B). The temperature was measured with a thermistor at the needle tip, the final protocol after iterative optimization was measured ten times.

### Cold pain model

A nonhazardous cold stimulus with linearly decreasing temperature was applied intradermally as previously described ^16^. Before injection, 4 ml of solution was loaded in a 5 ml syringe, connected to an extension line and a winged infusion set containing a 27G cannula (Injekt Luer Lock Solo, Original Perfusor Line 50 cm, Venofix A 0.4 × 16 mm, 30 cm, all from B.Braun, Melsungen, Germany). The tubing was fully immersed into an ice water bath contained in a polystyrol box with an inner volume of 0.5 l. There was a distance of 50 mm between tubing leaving the ice water and the needle tip. The syringe, inserted into a LabVIEW-controlled pump as described above, was flushed to the 2 ml mark. Starting at 5.7 ml/h, the injection rate was nonlinearly (quartic function) rising to 50 ml/h within 90 s and was kept constant thereafter for another 60 s, delivering a total volume of 1288 µl per injection. This led to a linear temperature decrease in the range of 21°C and 6°C (–0.33°C/s), followed by a plateau phase at ∼4°C (Figure S1C). The temperature was measured with a thermistor at the needle tip, the final protocol after iterative optimization was measured ten times.

### Study population

The study included healthy human subjects of both sexes, aged between 18 and 70 years and with full legal capacity. To ensure an equal number of each sex in the study population, only subjects of one sex were included as soon as the number of subjects with the other sex had reached half of the calculated sample size. Exclusion criteria were participation in another study, ongoing or within the last 4 weeks, medication intake (except contraception) or drug abuse, for female subjects a positive pregnancy test or breastfeeding, a verified body temperature above 38°C, known allergic diseases, in particular asthmatic disorders and skin diseases or a sensory deficit, skin disease or hematoma of unknown origin in examination of the test site. Subjects were recruited by means of a notice at the Medical University of Vienna.

### Hypotheses

The goal of this study was to show whether Na_V_1.8 inhibitor suzetrigine reduces six established modalities to induce pain to a similar degree. This is reflected by six primary hypotheses: 1. Pain induced by electrical stimulation is reduced by suzetrigine 1 µM compared to control. 2. Pain induced by mechanical stimulation (pin prick) is reduced by suzetrigine 1 µM compared to control. 3. Area under the curve of pain (‘Pain AUC’) induced by intracutaneous capsaicin 7.6 ng is reduced by suzetrigine 1 µM compared to control. 4. Pain AUC induced by intracutaneous acidification is reduced by suzetrigine 1 µM compared to control. 5. Pain AUC induced by intracutaneous heating is reduced by suzetrigine 1 µM compared to control. 6. Pain AUC induced by intracutaneous cooling is reduced by suzetrigine 1 µM compared to control. The secondary hypothesis is: The pain induced by the 6 modalities is altered to a different degree by suzetrigine 1 µM.

### Sample size considerations

For all pain models, a reduction of pain (i.e. the Pain AUC) of 50% was considered as the minimal relevant effect size. The number of cases required was calculated separately for each pain modality. All calculations were done with nQuery (version 9.7) and were based on a power of 80% and a two-sided significance level of 0.05. For the electrical, mechanical and capsaicin pain models, data regarding period effects was not available in the literature, a rather weak correlation between two periods was assumed (ρ = 0.3). The power calculations for electrically and mechanically induced pain were done using data from literature ^23,24^, resulting in a sample size of 7 and 20 subjects, respectively. For capsaicin-induced pain the calculation was based on data from our previous study involving capsaicin injections ^14^ and resulted in a sample size of 13 subjects. For the acid-, heat- and cold pain models, the sample sizes were calculated using data from our previous studies ^15–17^, which also allowed to restrict the analysis to periods that were at most two periods apart from the respective control, to align with the design of this study. This resulted in a required number of cases of 66, 32 and 28 subjects, respectively. In our cold pain study ^16^ about ⅓ of subjects did not report any pain upon a cold injection, despite ⅓ reporting high pain values. In the prior study 50% (18/36) of subjects had no rating exceeding 10 (0–100 scale). Hence, for this study only subjects with at least one rating exceeding 10 in the familiarization were included in the per protocol analysis. Assuming a binomial distribution with a 50% chance for a responder, sampling 66 subjects has a 91% chance to acquire 28 or more subjects. The largest sample required was 66 participants for the acid pain model. To compensate for a maximum dropout rate of 5%, the planned sample size was increased to 70 subjects.

### Analysis plan

The intention-to-treat set includes subjects who had at least one cannula inserted. The per-protocol-analysis set comprises all subjects who did not violate the pre-specified protocol. All protocol deviations are listed in the study report. The primary analysis was done using the per-protocol dataset.

### Outcome variables and Initial Data Analysis

The outcome variables were based on the pain ratings. For electrical stimulation the arithmetic mean of all provided pain ratings was divided by the number of delivered stimuli (up to 23). For mechanical stimulation the geometric mean pain rating of the three consecutive stimuli was calculated. For the capsaicin pain model, the ‘Pain AUC’ was calculated by integration from the start to the final zero ratings. For the continuous injection pain models, the ‘Pain AUC’ was integrated from the start until the end of the injection using the trapezoidal rule. In an Initial Data Analysis, the distribution of Pain and Pain AUC values were pre-specified to be examined for a necessary transformation. Data of the prior studies with the employed models favored a log transformation. Time courses of data were visualized in deciles, calculated with the Harrell-Davis quantile estimator.

### Statistical methodology and Analysis

Descriptive time courses (panels A). For each substance and grid point, the ratings of all participants (pooled over periods) were summarized by Harrell-Davis estimates of the 10th–90th percentiles in steps of 10%. For cold, the axis is temperature during the cooling ramp (0–95 s) and time during the subsequent plateau (95–150 s). Electrical stimulation was stopped once pain ratings reached at least 30. To avoid raw percentiles at high currents representing only the least sensitive participants, percentiles were derived from the Bayesian censored model described below.

Distribution of the primary outcomes (panels B). Violin plots and boxplots (median, interquartile range, whiskers at the 10th and 90th percentiles); lines connect the values of each participant.

Primary analysis (panels C). As prespecified, each primary outcome was analyzed with a linear mixed model. Injection type and period were added as fixed effects, cannula insertion pain as covariate, and each participant had a random intercept. Electrical, mechanical and capsaicin stimulation had three substances (control, suzetrigine, lidocaine) and three periods (Williams design). Acid, heat and cold had two substances and two periods (2 × 2 crossover). The random intercept implies the compound-symmetry covariance structure prespecified for three periods. Models were fitted by restricted maximum likelihood. In the prespecified initial data analysis, scales were chosen from residual diagnostics. As a result, the electrical outcome was analyzed on the original scale and all other outcomes as log_10_(outcome + 1). Comparing a linear term for insertion pain with a penalized spline supported the linear term in five models. For mechanical stimulation, a nonlinear relation was evident (ΔAIC = 13.5, effective df 2.5). Therefore, this model used a penalized regression spline for insertion pain within a generalized additive mixed model.

Adjusted means were averaged over periods with equal weights, with insertion pain set to its sample mean. Each primary hypothesis was tested by the planned contrast suzetrigine versus control, and lidocaine versus control served as positive control. For log-transformed outcomes, contrasts were back-transformed to ratios of geometric means of outcome + 1, which are reported as percentage of control. In addition, the difference between back-transformed means is reported with delta-method CIs. For the electrical outcome, the prespecified mean difference was complemented by a ratio, obtained by delta-method re-expression of the same fitted model on the log scale.

Pain-onset threshold (panels D; exploratory). For heat, acid, cold and electrical stimulation, stimulus intensity increased during the test. For these modalities, pain onset was analyzed as a time-to-event outcome on the stimulus axis. Onset was defined as the point after which no rating of 0 occurred until the end of stimulation. Each threshold is therefore interval-censored between the stimulus at the last rating of 0 and the next rating. Curves ending with a rating of 0 were right-censored. For cold, the temperature axis covered the cooling ramp; onsets after 95 s were right-censored at the temperature reached at 95 s. Substances were compared in a discrete-time proportional-hazards model: complementary log-log regression on person-period data with substance, period and insertion pain as fixed effects, a spline baseline hazard and a participant random intercept. Mean thresholds (restricted to the tested range; geometric means for current) were derived from this model by standardization over all curves, integrating over the random intercept. Confidence intervals were obtained by participant-level bootstrap with refitting, and p-values by within-participant permutation of substance labels. In panels D, points show the stimulus at the last rating of 0, with lines connecting the curves of a participant and violins showing their distribution. Symbols with error bars show the model-based mean thresholds, and the bottom element shows the difference (electrical: ratio) to control, each with 95% CI.

Time-resolved effects (panels E; exploratory). For acid, heat and cold, individual ratings during the injection were modelled with generalized additive mixed models on log_10_(rating + 1). Each model included substance, period, a smooth of insertion pain, substance-specific smooths of the stimulus, participant-specific factor smooths, and AR(1) errors within each curve. The stimulus axis was pH for acid and temperature for heat. For cold, it was time since injection onset; results are shown against temperature during the ramp. A Tweedie model served as a plausibility check. The effect is the difference between suzetrigine and control in rating points of the population-level curves. A ratio was not used because control ratings are close to zero at stimulus onset. Simultaneous 95% confidence bands were obtained by simulation from the approximate posterior of the coefficients, using the maximum standardized deviation across the stimulus range. For electrical stimulation, a Bayesian censored generalized additive mixed model was used. Ratings after reaching a pain rating of 30 were treated as right-censored. The model contained substance-specific factor smooths of log current, period, insertion pain and a participant random slope. The effect is the difference in median predicted rating across participants, with a simultaneous 95% credible band.

Comparison of modalities (Fig. 8). The protocol specified a secondary hypothesis of differing effects across modalities. Each modality’s effect was expressed as the percentage reduction (control − suzetrigine)/control of the adjusted means of the primary model, back-transformed to the original scale for log models. Uncertainty was quantified by a participant-level cluster bootstrap (10,000 replicates): in each replicate, participants were resampled and all six primary models were refitted. This preserves the correlation between modalities measured in the same participants. We report bias-corrected and accelerated (BCa) 95% CIs. The bootstrap estimates are not necessarily identical to the model-estimated percentages in the respective panels C. Homogeneity of the six reductions was tested with a Wald statistic using the bootstrap covariance matrix (χ²_5_), with a bootstrap null distribution as sensitivity analysis.

Sex. Each primary model was extended by sex and the substance × sex interaction, and interaction contrasts (ratios of treatment ratios) were tested without adjustment.

General. Tests were two-sided with α = 0.05. As prespecified, the six modalities were regarded as separate studies, without adjustment for multiplicity. All analyses beyond the primary contrasts are exploratory. Analyses used R 4.5.2 (*nlme*, *mgcv*, *emmeans*, *glmmTMB*, *icenReg*, *brms*).

## Results

The study had 67 participants. In the first participant the protocol was not completed due to a technical issue (data not further considered). The protocol was completed by 33 female and 33 male subjects with a median age of 22 years and a range of 18–50 years (Fig. 1). Results are presented in order of testing. For each stimulus, visualization includes in panel A the median ± percentiles of pain ratings, in panel B the distribution of primary outcome parameters and in panel C the estimated mean group differences. Exploratory analysis showed that the effects were not sex-dependent in any of the models used (‘sex’*’treatment’, *p* ranging from 0.15 to 0.96).

### Na_V_1.8 inhibition does not alter pain induced by the chosen electrical stimulation

In contrast to lidocaine, electrical stimulation was barely influenced by suzetrigine (Fig. 2A), which is also represented in the outcome parameter (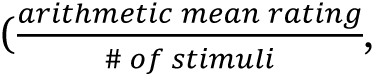 Fig. 2B). Compared to control, suzetrigine did not significantly reduce electrically induced pain (estimate 98%, 95% CI 91 to 104%, p = 0.43, Fig. 2C). In contrast, lidocaine reduced it to 74% (95% CI 69 to 81%, p < 0.001). Exploratory analysis revealed that electrical threshold in control (0.45 mA, CI 0.41–0.48) was not different after injection of suzetrigine (0.44 mA, CI 0.41–0.49), but after injection of lidocaine (0.62 mA, CI 0.53–0.72, Fig. 2D). The termination criterion being the first pain rating of ≥ 30 was reached by the majority of subjects. Compared to control, cumulative incidence was not reduced by suzetrigine but by lidocaine (p < 0.001 and p = 0.104, respectively, not shown). A generalized additive model was used to quantify the absolute pain rating differences to control, which illustrates that suzetrigine makes no difference at most intensity levels, whereas lidocaine differs for all but the first five intensity levels (0.47–19.84 mA; Fig. 2E).

**Figure 2.**
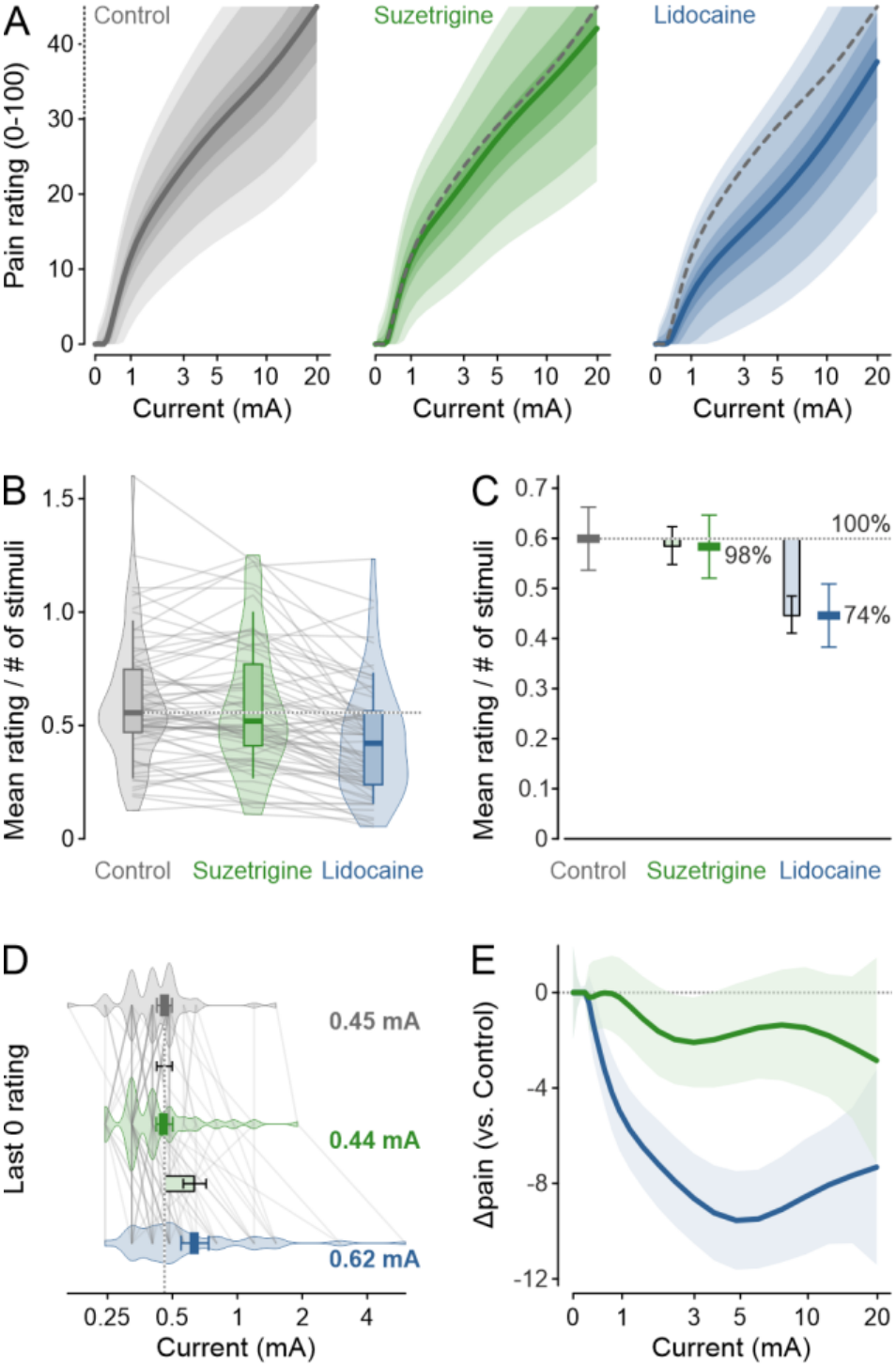
Na_V_1.8 inhibition in electrically induced pain. **A)** Pain was induced by constant current stimulation trains of 5 pulses separated by 16 ms. Currents were exponentially increased. The testing was interrupted when a pain rating of at least 30 was reached. Percentiles for the pain rating-dependence on applied current were estimated by a Bayesian censored mixed model with a Markov Chain Monte Carlo algorithm. The y-axis above 30 is dashed to reflect the experimental protocol. To include zero, this is plotted on a pseudologarithmic (asinh) x-axis. **B)** Distribution of the primary outcome parameter mean rating/number of stimuli. This was chosen as a lower number of stimuli until the end of the trial reflects higher sensitivity. Results are visualized by a violin and a boxplot (with median, box reflects interquartile range, whiskers 10–90 percentile). Lines represent individual participants. **C)** Analysis of the primary outcome, adjusted means with 95% CIs and estimated multiplicative contrasts with 95% CIs. **D)** The last zero rating, with non-zero ratings thereafter, as a threshold estimate. Individual results are connected, the distribution is illustrated by a violin plot with an overlaid estimated mean with 95% CIs and the estimated contrast with 95% CI. **E)** Absolute pain rating difference between suzetrigine/lidocaine and control derived from a Bayesian censored generalized additive mixed model, presented with simultaneous credible bands.

### Na_V_1.8 inhibition reduces mechanical pin prick pain

Pain induced by mechanical pin prick was substantially reduced by suzetrigine. This applies to all three repetitions (Fig. 3A) and also the geometric mean pain rating as prespecified outcome parameter (Fig. 3B). The test prespecified in the statistical analysis plan (linear mixed model on transformed pain values, log_10_(x+1)) yields p < 0.001 for both contrasts. However, there were more zero ratings than expected. As the geometric mean becomes zero with one of the three measurements being zero, this overamplifies inhibition. We therefore report the effect sizes from a Tweedie model, which models the zeros directly and is therefore more suitable for the observed distribution. This not prespecified analysis supports the same conclusion. Compared to control, suzetrigine reduced mechanically induced pain to 50% (95% CI 40 to 63%, p < 0.001, Fig. 3C). Lidocaine reduced pain to 14% (95% CI 9 to 19%, p < 0.001). Pain ratings increased with the stimulus number (p < 0.001, no interaction of ‘stimulus’*’treatment’).

**Figure 3.**
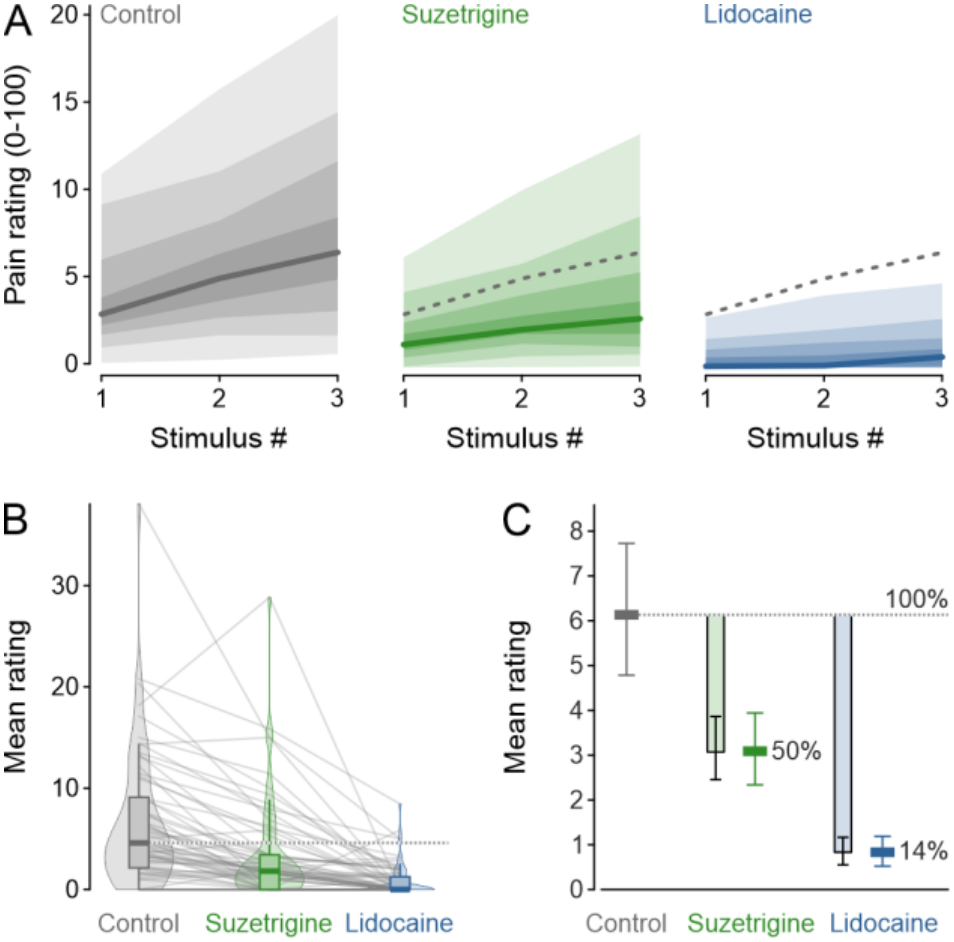
Na_V_1.8 inhibition reduces mechanical pin prick pain. **A)** Pain was induced with a force of 3.65 N, generated by a Neuropen equipped with a stronger spring. The three subsequent stimuli per spot caused rising pain ratings. The distribution is visualized with the median as a solid line and decreasing color shades for percentiles more distant from the median (Harrell-Davis percentiles in 10% steps). The median pain ratings of the control are provided in dashed form as a visual reference in the panels with suzetrigine or lidocaine coinjection. **B)** Distribution of the primary outcome parameter, calculated as geometric mean of the pain ratings, visualized by a violin and a boxplot (with median, box reflects interquartile range, whiskers 10–90 percentile). Lines represent individual participants. **C)** Analysis of the primary outcome, adjusted means with 95% CIs and estimated multiplicative contrasts with 95% CIs from the Tweedie model to avoid bias.

*Na_V_1.8 inhibition reduces capsaicin-induced pain*

Pain induced by capsaicin injection was also clearly reduced by suzetrigine and lidocaine (Fig. 4A,B). Compared to control, suzetrigine reduced capsaicin-induced pain to 54% (95% CI 43 to 67%, p < 0.001, Fig. 4C). Lidocaine reduced pain to 15% (95% CI 12 to 19%, p < 0.001). In an exploratory analysis, suzetrigine reduced the peak rating as well as the duration of the pain (p < 0.001 each).

**Figure 4.**
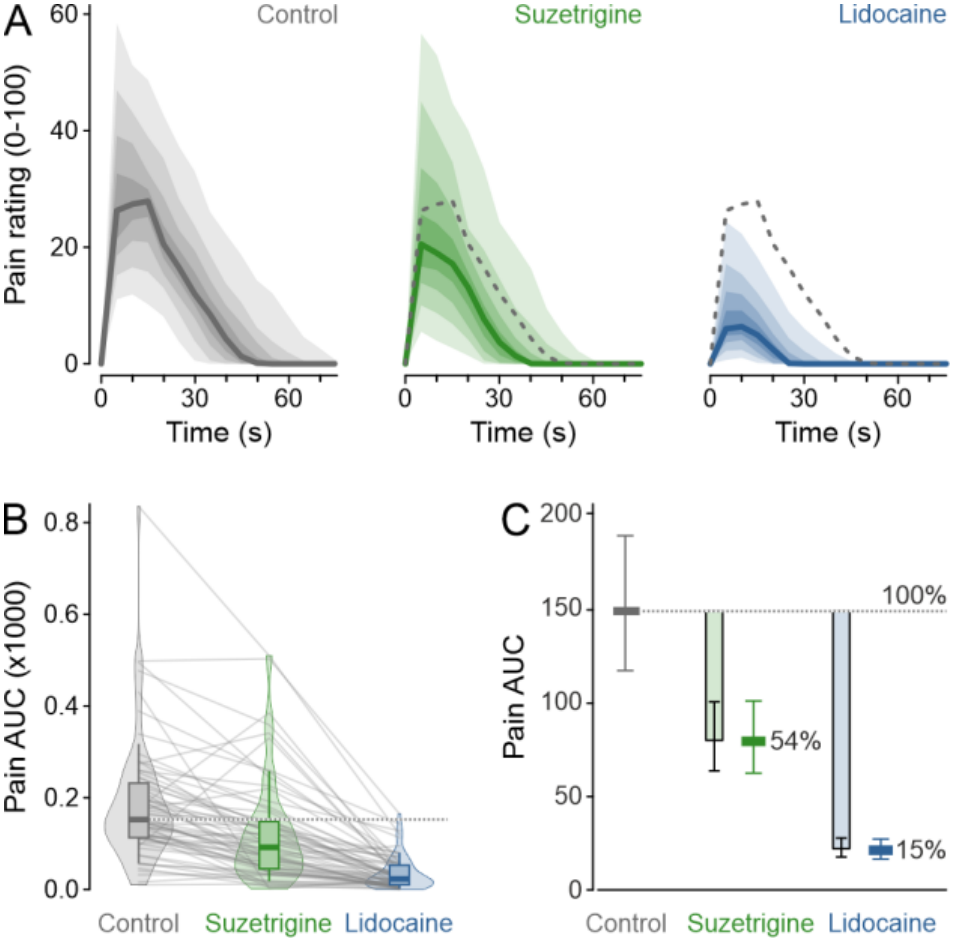
Na_V_1.8 inhibition reduces capsaicin-induced pain. **A)** Time courses of pain ratings after injection of capsaicin (0.5 µM, 7.6 ng in 50 µl). The distribution is visualized with the median as a solid line and decreasing color shades for percentiles more distant from the median (Harrell-Davis percentiles in 10% steps). The median pain ratings of the control are provided in dashed form as a visual reference in the panels with suzetrigine or lidocaine coinjection. **B)** Distribution of the primary outcome parameter Pain AUC, calculated as integral over all pain ratings, visualized by a violin and a boxplot (with median, box reflects interquartile range, whiskers 10–90 percentile). Lines represent individual participants. **C)** Analysis of the primary outcome, adjusted means with 95% CIs and estimated multiplicative contrasts with 95% CIs.

### Na_V_1.8 inhibition reduces acid-induced pain

Suzetrigine substantially reduced pain elicited by acid injection (Fig. 5A,B). Compared to control, suzetrigine reduced acid-induced pain to 33% (95% CI 20 to 54%, p < 0.001, Fig. 5C). In an exploratory analysis, as a measure of the pain threshold, for each subject, the point after which no rating of zero occurs any more was determined. Compared with 46/66 (70%) subjects with control solution, only 24/66 (36%) subjects reached this pain threshold with suzetrigine (p < 0.001, Exact McNemar Test). Suzetrigine shifted the mean threshold by –0.50 pH units (95% CI –0.32 to –0.67, p < 0.001, Fig. 5D). As a further exploratory analysis, a generalized additive model quantifies the absolute pain rating differences between suzetrigine and control. Sample size affects at which pH this reaches significance level, which is below pH 7.25 in the present dataset (Fig. 5E).

**Figure 5.**
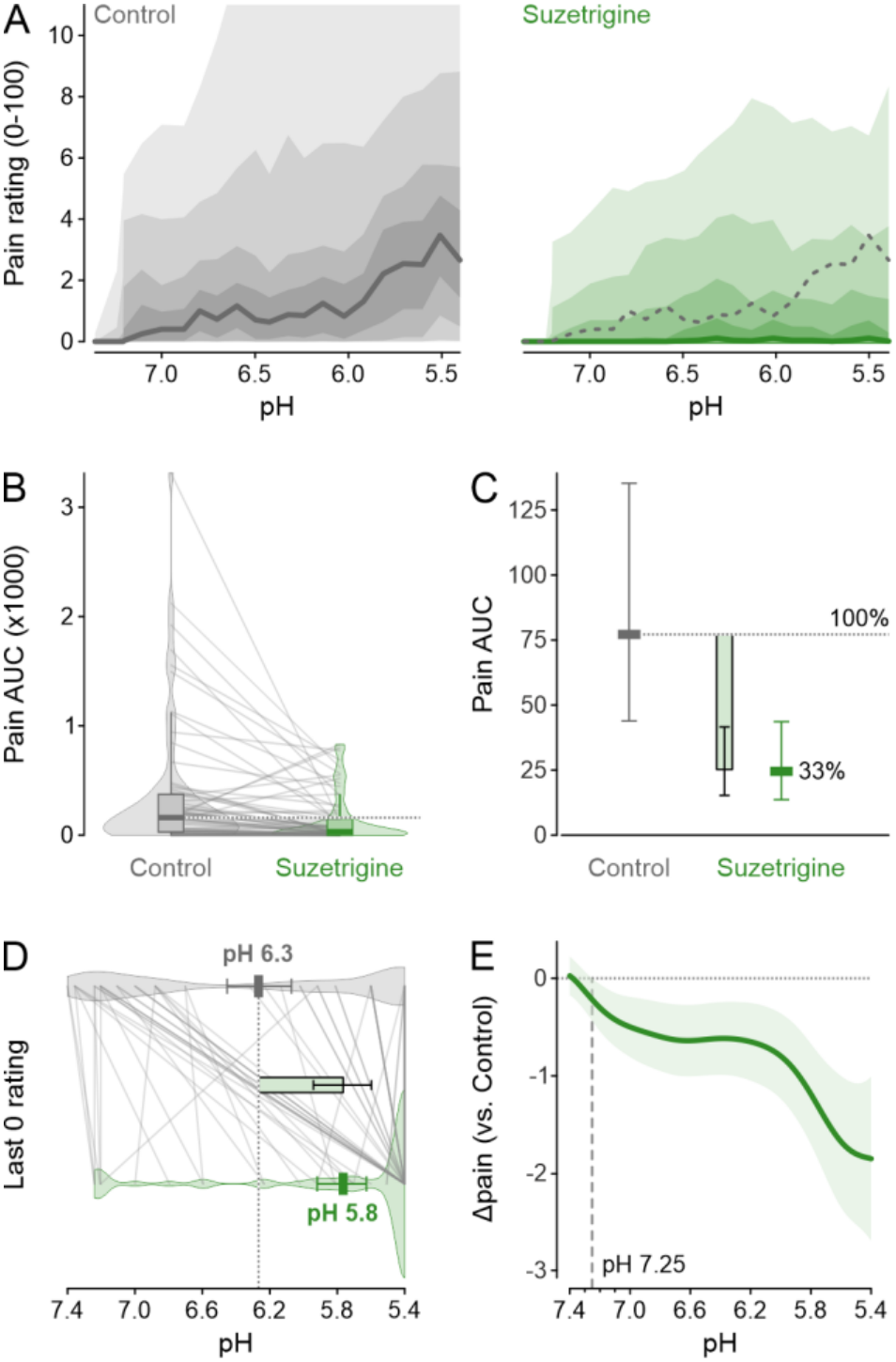
Na_V_1.8 inhibition reduces acid-induced pain. **A)** Pain ratings visualized against the pH for increasingly acidic injection (pH 7.36–5.40). The distribution is visualized with the median as a solid line and decreasing color shades for percentiles more distant from the median (Harrell-Davis percentiles in 10% steps). The median pain ratings of the control are provided in dashed form as a visual reference in the panel with suzetrigine coinjection. **B)** Distribution of the primary outcome parameter Pain AUC, calculated as integral over all pain ratings, visualized by a violin and a boxplot (with median, box reflects interquartile range, whiskers 10–90 percentile). Lines represent individual participants. **C)** Analysis of the primary outcome, adjusted means with 95% CIs and estimated contrast with 95% CI. **D)** The last zero rating, with non-zero ratings thereafter, as a threshold estimate. Individual results are connected, the distribution is illustrated by a violin plot with an overlaid estimated mean with 95% CIs and the estimated multiplicative contrast with 95% CI. **E)** Absolute pain rating difference between suzetrigine and control derived from a generalized additive model, presented with simultaneous confidence band.

### Na_V_1.8 inhibition reduces heat-induced pain

Heat-induced pain was also clearly reduced by suzetrigine (Fig. 6A,B). Compared to control, suzetrigine reduced heat-induced pain to 51% (95% CI 37 to 69%, p < 0.001, Fig. 6C). Exploratory analysis of pain threshold revealed that suzetrigine shifts the mean threshold by +1.5°C (95% CI +0.4 to +2.7, p = 0.019, Fig. 6D). As a further exploratory analysis, a generalized additive model quantifies the absolute pain rating differences between suzetrigine and control. Sample size affects at which temperature this reaches significance level, which is above 44.1°C in the present dataset (Fig. 6E)

**Figure 6.**
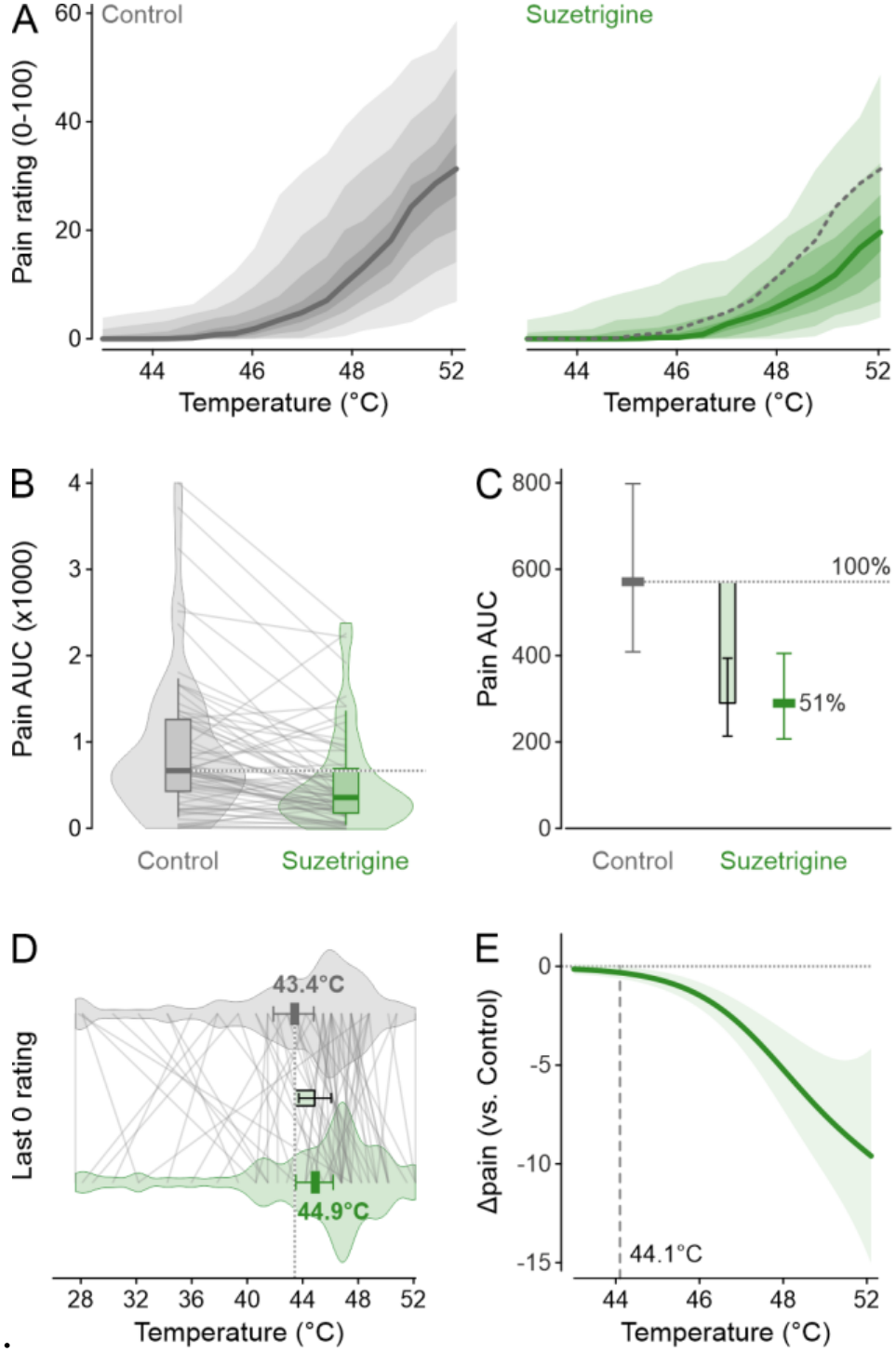
Na_V_1.8 inhibition reduces heat-induced pain. **A)** Pain ratings visualized against the temperature. The distribution is visualized with the median as a solid line and decreasing color shades for percentiles more distant from the median (Harrell-Davis percentiles in 10% steps). The median pain ratings of the control are provided in dashed form as a visual reference in the panel with suzetrigine coinjection. **B)** Distribution of the primary outcome parameter Pain AUC, calculated as integral over all pain ratings, visualized by a violin and a boxplot (with median, box reflects interquartile range, whiskers 10–90 percentile). Lines represent individual participants. **C)** Analysis of the primary outcome, adjusted means with 95% CIs and estimated contrast with 95% CI. **D)** The last zero rating, with non-zero ratings thereafter, as a threshold estimate. Individual results are connected, the distribution is illustrated by a violin plot with an overlaid estimated mean with 95% CIs and the estimated multiplicative contrast with 95% CI. **E)** Absolute pain rating difference between suzetrigine and control derived from a generalized additive model, presented with simultaneous confidence band.

### Na_V_1.8 inhibition does not alter pain in sustained cold

For cold-induced pain, 57/66 (86%) subjects reported at least one pain rating of >0 in the familiarization injection, and were therefore tested for cold. Per protocol, only subjects with at least one rating >10 in the familiarization were included in the analysis (34/66 subjects, 52%). Compared to control, suzetrigine did not reduce cold-induced pain (estimate 57%, 95% CI 29 to 113%, p = 0.105, Fig. 7C). Exploratory, suzetrigine shifted the threshold (estimate –2.2°C, 95% CI 0.0 to –4.6, p = 0.050, Fig. 7D). As a further exploratory analysis, a generalized additive model quantified the absolute pain rating differences between suzetrigine and control. Sample size affects at which temperature this reaches significance level, which is below 6.6°C in the present dataset (Fig. 7E).

**Figure 7.**
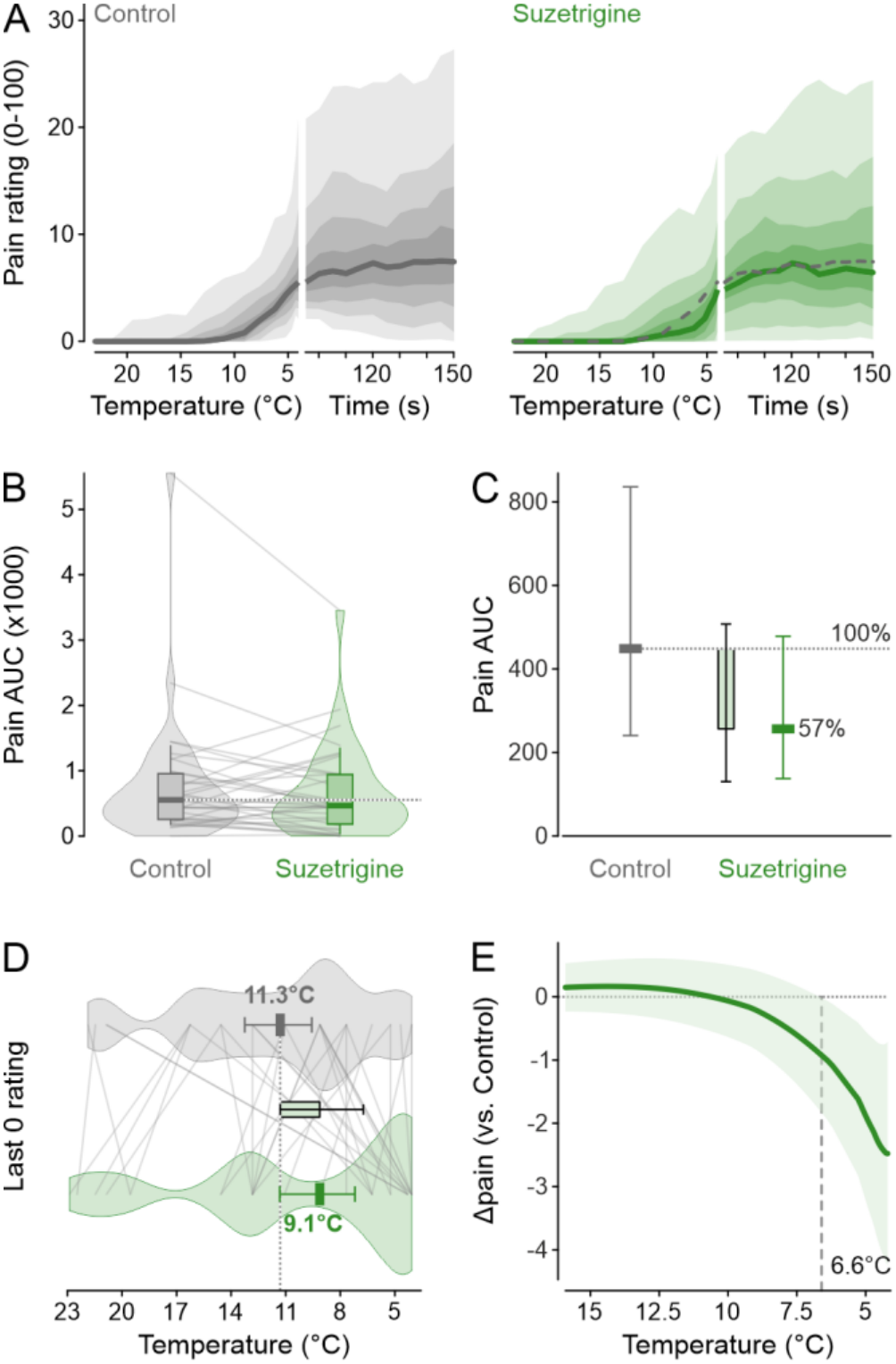
Na_V_1.8 inhibition does not alter sustained cold pain, but pain reported at the end of the temperature ramp. **A)** Pain ratings visualized against the temperature during the cooling phase (0–95 s) and vs the time (95–150 s) during the final phase of about 4°C. The distribution is visualized with the median as a solid line and decreasing color shades for percentiles more distant from the median (Harrell-Davis percentiles in 10% steps). The median pain ratings of the control are provided in dashed form as a visual reference in the panel with suzetrigine coinjection. N = 57 subjects, as the 9 subjects without cold-induced pain in the familiarization run were not evaluated, as predefined per protocol. **B)** Distribution of the primary outcome parameter Pain AUC, calculated as integral over all pain ratings, visualized by a violin and a boxplot (with median, box reflects interquartile range, whiskers 10–90 percentile). Lines represent individual participants. **C)** Analysis of the primary outcome, with estimated means and 95% CI as well as the contrasts with 95% CIs. **D)** The last zero rating, with non-zero ratings thereafter, as a threshold estimate. Individual results are connected, the distribution is illustrated by a violin plot with an overlaid estimated mean with 95% CIs and the estimated multiplicative contrast with 95% CI. **E)** Absolute pain rating difference between suzetrigine and control derived from a generalized additive model, presented with simultaneous confidence band.

**Figure 8.**
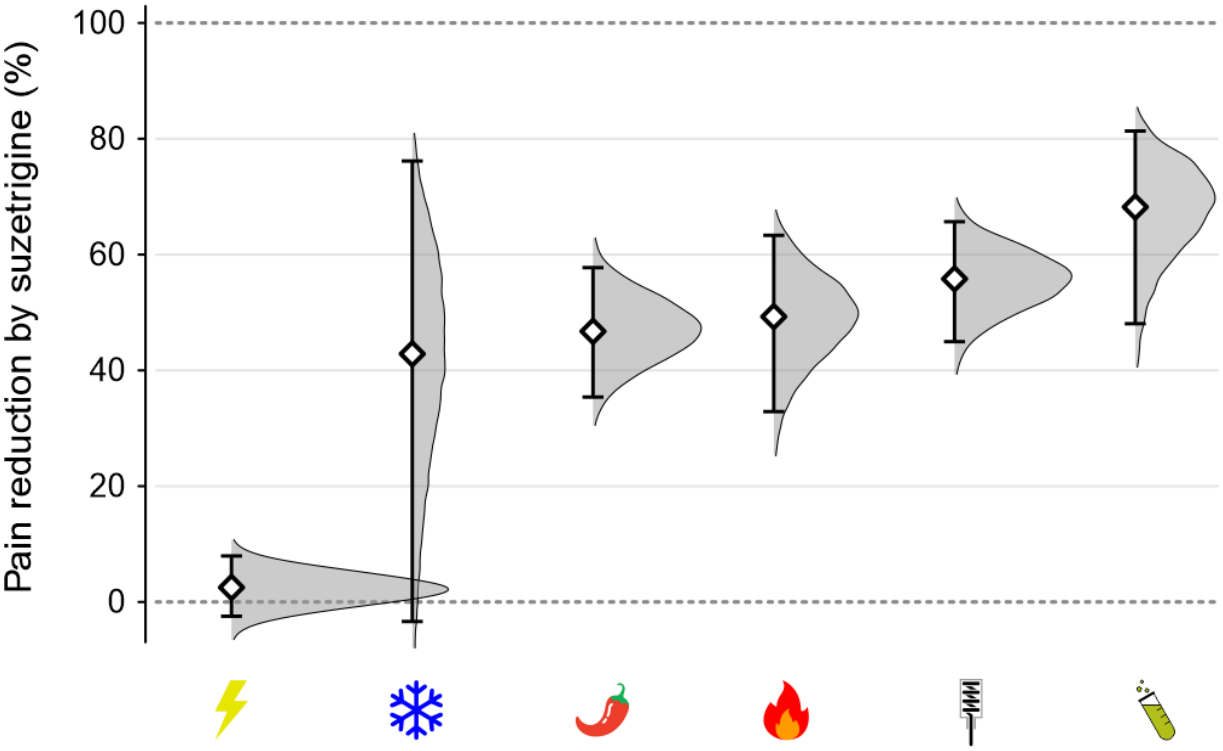
Pain reduction by Na_V_1.8 inhibition is modality-specific. Inhibition of pain compared to the control experiment for all 6 modalities. Bootstrap distributions of percentage reduction for each pain model, with point estimates, and bootstrapped BCa 95% CIs. The estimates are sorted by increasing level of inhibition.

### Pain reduction by Na_V_1.8 inhibition is modality-specific

This ranges from the chosen electrical stimuli, which were not significantly inhibited by suzetrigine to the highest inhibition observed for acid-induced pain (Fig. 8). Formally, the null hypothesis that pain inhibition is not different between the modalities, was tested using a Wald-type statistic. The Wald test argues against a homogeneity of percentage reductions (Chi-squared = 194, p < 0.0001).

## Discussion

The six tested pain modalities reflect different neuron populations, with variable expression of the targeted Na_V_1.8. The translational approach provides the basis for testing the efficacy against further clinical symptoms.

Aside from the expression profile, the specific electrophysiological properties of Na_V_1.8 suggest that its contribution depends on the action potential frequency. A larger role in high frequencies indicates a larger inhibition for high levels of pain ^25^. The issue is complex, as suzetrigine shortens the refractory period, which has been shown to even increase action potential rate in a narrow low frequency range. Notably, the noxious stimuli used in this study are expected to vary significantly in the frequencies they generate.

Electrical stimulation with rising intensity recruits fibers due to their electrical excitability. Myelinated fibers are electrically more excitable than non-myelinated ones, but the electrode configuration affects the differences. In fact, Na_V_1.8 was shown to be expressed in the majority of human DRG neurons ^26,27^ and Na_V_1.8-driven currents were measurable across small-, medium- and even large-diameter neurons ^28^. This suggests functional Na_V_1.8 also being present in nociceptive Aδ-fibers, and even nociceptive Aβ-fibers ^29^. So even if the electrical stimulus is not preferentially activating C-fibers, suzetrigine should have shown an effect on pain, if Na_V_1.8 had been implicated. Most importantly, the simulation was optimized to cover a large range of tolerable intensities, but this occurs by rising currents and therefore further recruitment of additional axons. At every intensity only a train of five action potentials is elicited (0.6 ms stimulation at 16 ms intervals, equaling 62.5 Hz). Thus, among the six modalities, this is the only one where the action potential frequency and count does not rise with the stimulus intensity, as soon as the threshold has been reached in a respective axon. Probing the effects of suzetrigine in native human DRG neurons confirmed a modest effect on the threshold and upstroke of the first action potential, but a key role of Na_V_1.8 in repetitive firing ^25^. This might explain the lack of effect of suzetrigine in this modality, at least with the chosen stimulus parameters. Electrical pain was significantly reduced by lidocaine, but the effect was considerably smaller compared to the mechanical and capsaicin pain models (Fig. 2C). This might be, at least in part, due to the well-known use-dependent action of lidocaine on sodium channels. Inhibition of Na_V_1.7 and Na_V_1.8 by lidocaine is frequency-dependent with higher frequencies resulting in more inhibition ^21,30^. An alternative explanation for the lack of effect might be an action potential induction at a depth, which is not exposed to the applied inhibitor directly or by diffusion. However, this would result in a high level of inhibition at weak and locally acting currents and less inhibition at stronger and deeper-reaching currents. The opposite was observed, with the largest difference to control at the highest currents. In an exploratory analysis, there was a small window of stimulation intensities with a significantly lower pain after suzetrigine exposure, but even in this small range, the extent thereof might not be clinically relevant.

Mechanical stimulation was designed to have a high non-piercing intensity. This also activates low-threshold mechanoreceptors, but at least in naive skin these do not contribute to pain. The latter is encoded by mechanosensors with a high threshold or with a wide-dynamic range. This mechanically induced pain was inhibited by suzetrigine to about half. A-fiber mechanonociceptors and C-fiber nociceptors primarily respond to intense mechanical punctate stimuli. The stimulation with 3.65 N is well above the mechanical thresholds, allowing to assume a high frequency discharge. Indeed, pin prick stimulation generates frequencies of up to 60 Hz in C-fibers ^31^, and peak instantaneous frequencies of ∼200 Hz in A-fibers ^29^. Notably, both fiber types express Na_V_1.8 in a large fraction ^26,27^.

Capsaicin stimulation was performed with a low capsaicin dose, to achieve a fully TRPV1-dependent short pain period with medium intensity, allowing short intervals between injections. Most TRPV1-positive nerve fibers express Na_V_1.8, which explains why capsaicin-induced pain is abolished after Na_V_1.8 lineage ablation ^32^. The full coverage of this population and the abundant expression explain the inhibition of capsaicin-induced pain by suzetrigine. Nevertheless, the extent of the inhibition to about half of the pain compared to the control could not be predicted by prior findings.

Acid-induced pain was the modality with the largest fractional inhibition by suzetrigine. The largest absolute reductions in peak pain ratings by suzetrigine occur for more intense stimuli such as capsaicin and heat. There is a substantial TRPV1 component in acid-induced pain ^15^, in particular below pH 6.1. However, this does not explain why this modality has a larger inhibition than the capsaicin model, which fully depends on TRPV1 ^33^. The injection pain models might have a small local mechanical distention component contributing to pain. With acid causing only low pain levels, the additional inhibition of such a mechanical component by suzetrigine might have more relevance compared to more painful stimuli. Extracellular acidosis can enhance inhibitor binding to Na_V_1.8, resulting in stronger channel blockade and prolonged drug-bound dwell times ^34^, which might, due to structural similarities of inhibitors, also apply to suzetrigine.

Heat-induced pain was inhibited to about half of the control. The degree of inhibition by suzetrigine matches the experiments with capsaicin stimulation, which is in line with a principal role of TRPV1 in both modalities. Noxious heat typically produces mean C-fiber discharge rates in the low-to medium range, reaching approximately 10–15 Hz during rapid heating. However, with the slow rate of 0.13°C/s used in our study, a substantially lower mean discharge frequency should be expected ^35^. As above, the extent of the inhibition to about half of the pain compared to the control could not be predicted by prior findings.

Cold-induced pain is interindividually most variable, resulting in the most unpredictable of the chosen pain models. It was expected that only ⅔ would complete this protocol, due to the chosen pain stimulus not eliciting any pain in ⅓ in our prior study ^16^. This was also used for the power calculation; therefore, it was positive that 86% (57 out of 66) of the subjects had non-zero ratings in the familiarization and were therefore tested. Surprisingly, suzetrigine had no effect on the AUC of the pain ratings, a measure intentionally dominated by the one-minute long ∼4°C plateau phase. In the exploratory analysis, the cold pain threshold was shifted by 2.2°C, which is in accordance with our previous study, in which Na_V_1.8 inhibitor PF-06305591 shifted it by 2.5°C ^16^. Below a temperature of 6.6°C the application of suzetrigine reduced pain. This is in line with a reduced pain during the temperature ramp, but not at the cold temperature plateau observed in the prior study with Na_V_1.8 inhibitor PF-06305591 ^16^. Prior animal data were not predictive for our finding, as in Na_V_1.8 knockouts the acetone cooling test was unchanged, but there was a place preference at 5°C ^36^. The present results are also in clear contrast to those obtained in mice, suggesting that ‘in the cold, Na_V_1.8 remains available as the sole electrical impulse generator’ ^37^. In another study, genetic deletion of Na_V_1.8 had little effect on acute cold sensing at temperatures ≥1– 5°C, but abolished nocifensive behavior during prolonged exposure to extreme cold (−5°C) ^38^. These findings suggest that Na_V_1.8 is dispensable for acute cold detection but becomes critical during sustained, intensely noxious cold stimulation, likely through recruitment of Na_V_1.8-expressing nociceptors. A contribution at lower temperatures than the 4°C tested in the present study remains to be assessed. Notably, noxious cold evokes very sparse firing rates of <1 Hz in C-fiber polymodal nociceptors ^39^. The above-mentioned importance of Na_V_1.8 particularly for higher frequencies might contribute to the lack of effect in sustained cold.

### Modality-specificity

For suzetrigine, there were no prior available human data which were in favor or against a modality specific action. However, a battery of different pain modalities has been tested for suzetrigine precursors VX-128 and VX-150. The VX-128 study was underpowered for detecting analgesic effects ^40^, whereas VX-150 significantly increased the pain tolerance threshold in the cold pressor test and increased the heat pain threshold, with the latter being in line with our findings. In contrast, the sustained cold stimulation was not affected by Na_V_1.8 inhibition in our study. For VX-150, no significant effects were reported for electrical stimulation (in line with our findings) and pressure application ^40^. The chosen modalities reflect the modes of excitation of peripheral nerve fibers in experimental models. The extent of the differences is surprising and should inform clinical use. In particular the effectiveness against acid-induced pain endorses testing in respective conditions, a local reduced pH occurs frequently in pathophysiology - in ischemia, in inflammation and in tumors. Na_V_1.8 blockers might differ in modality-specificity, as suzetrigine has limited reverse use-dependence, which contrast to e.g. A-887826 ^41^. In a recent phase 2b trial Na_V_1.8 inhibitor LTG-001 was shown to reduce pain scores significantly greater than placebo over the course of 48 hours after abdominoplasty. Nominally, the effect seems to be larger compared to suzetrigine ^13^, but phase III trials will need to confirm the efficacy ^42^. Comparison of mouse neurons from Na_V_1.8 knockout animals suggest that A-fibers action potentials depend on Na_V_1.8. In contrast, only a part of the C-fiber action potential relies on Na_V_1.8, which is largely tetrodotoxin-resistant ^5,43^.

### Limitations

The six pain models per subject resulted in long experiments, which precluded adding further substances or performing a concentration-response. Only lidocaine was added as positive control for models where this was not previously published, no other analgesics were tested for comparison. The study tested suzetrigine, which is so far the only approved Na_V_1.8 inhibitor, but further substances in development might have a different modality-dependence. Data were obtained from healthy subjects, which were younger than the average pain patient cohort. Finally, as the models tested local exposure, they do not provide guidance on the systemic dosage required to achieve the observed effects.

## Conclusion

There are currently 26 completed clinical trials with suzetrigine, most of which evaluated acute pain. In addition, there are 16 further studies registered in 2026, and these upcoming studies also investigate other aspects, e.g. the more chronic pain forms in diabetic neuropathic pain or arthritis. Local Na_V_1.8 inhibition by suzetrigine produced modality-dependent analgesia in experimental human pain models. This may help to determine whether the strong modality-specificity of the Na_V_1.8 inhibitor suzetrigine in humans is indicative of its clinical usefulness.

## Acknowledgements

Diethart Schmid supported optimizing syringe pump protocols, Andreas Gleiss supported the power calculation for study planning. Research and publication was supported by the Austrian Science Fund (FWF) grant KLI-924.

## Data Availability Statement

All data produced in the present study are available upon reasonable request to the authors. The approved Study Protocol and the CONSORT form accompany this study.

## Author contributions

FJR, SH and MJMF designed the study, and wrote the ethics application. TF and MJMF optimized the electrical stimulus, FJR and MJMF the mechanical stimulus, FJR conducted the experiments. SP supervised the experiments; SS supervised the whole project. SH performed the majority of the analysis. FJR, SH and MJMF designed the figures and wrote the manuscript. All authors read and approved the final manuscript.

## Abbreviations

DRG: dorsal root ganglion
NaV: voltage-gated sodium channel

---

**Figure S1.**
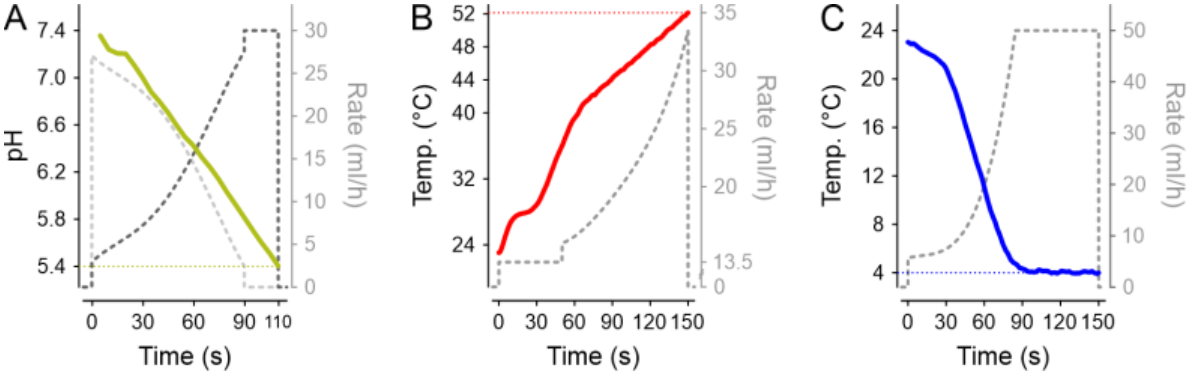
Injection-based pain models with ramp stimuli. Panels show the time course of the stimulus. The stimulus intensity is shown on the left axis, the preprogrammed pumping rate in ml/h on the right axis. For increasingly acidic stimulation, two pumps are used (**A**), thermal stimuli were delivered from a single pump with rising injection rate (**B,C**).

**Figure S2.**
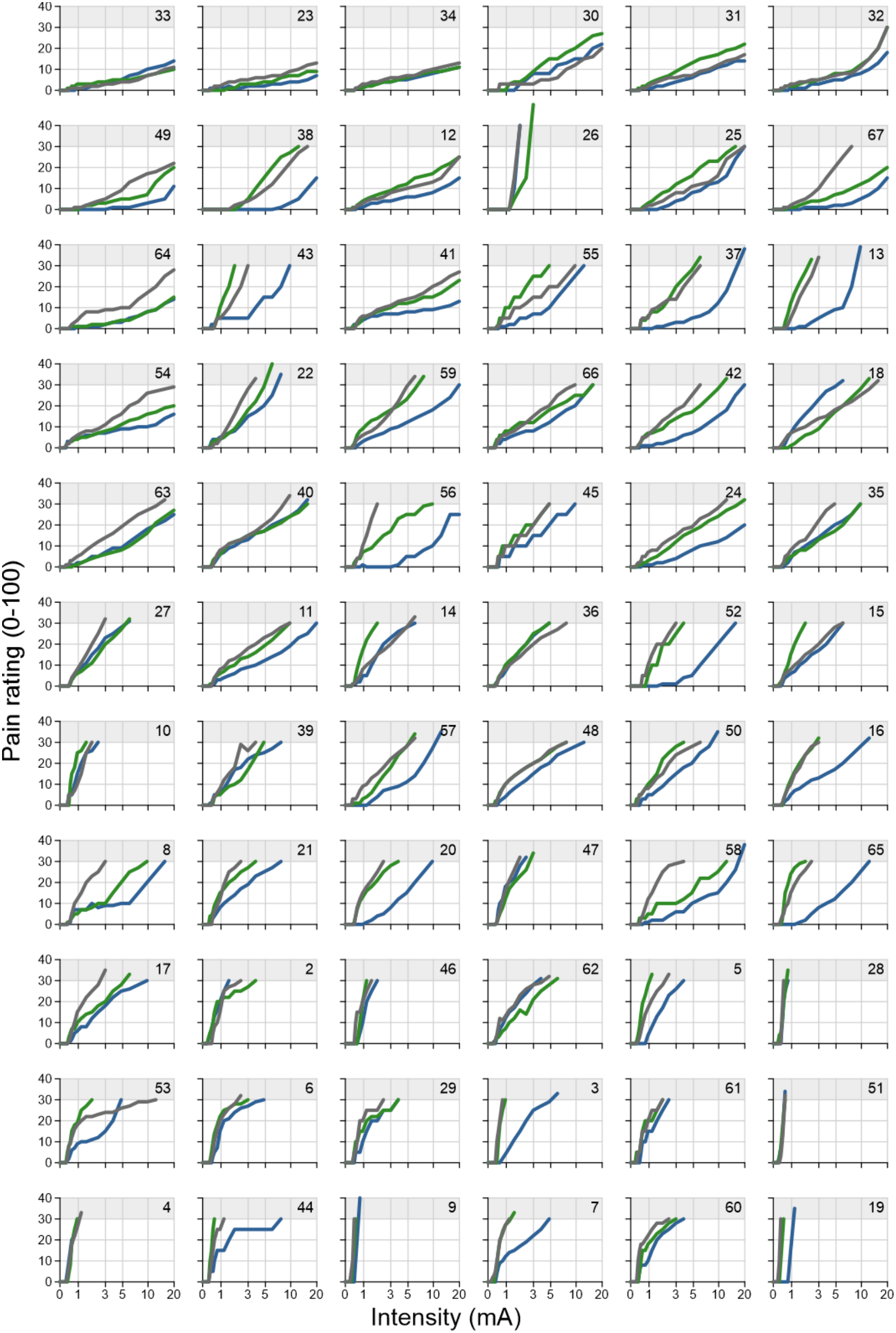
Raw data for electrically induced pain. Pain ratings separately for all subjects, sorted from lowest to highest outcome parameter of the control injection (and the suzetrigine or the lidocaine injection in case of identical values), represented on a pseudologarithmic (asinh) x-axis. Stimulation was terminated when a rating ≥ 30 was reached, represented by the area highlighted in light grey. Control in grey, suzetrigine in green, lidocaine in blue. Subject numbers allow comparison of individuals between stimuli.

**Figure S3.**
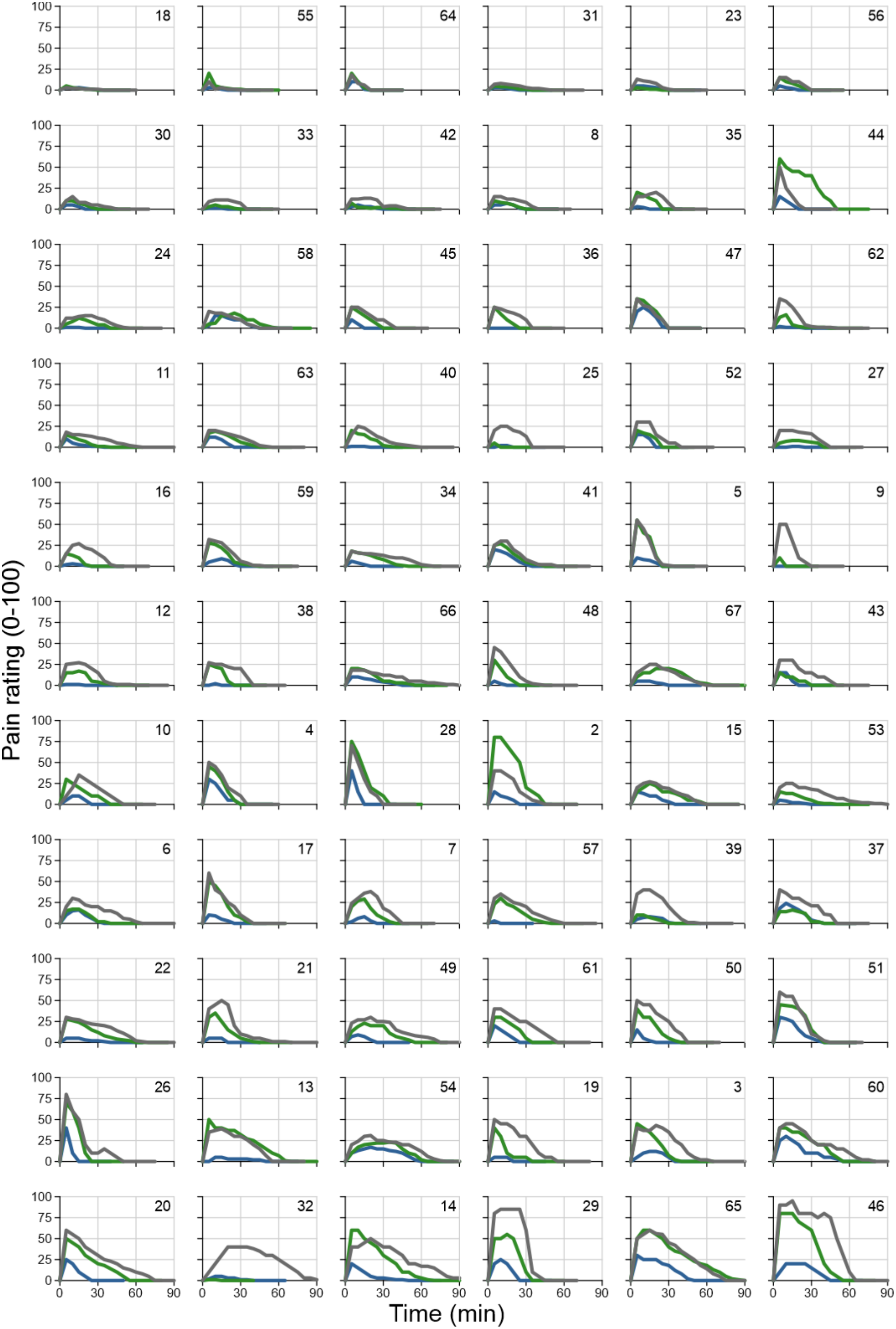
Raw data for capsaicin-induced pain. Pain ratings separately for all subjects, sorted from lowest to highest Pain AUC of the control injection (and the suzetrigine or the lidocaine injection in case of identical values). Control in grey, suzetrigine in green, lidocaine in blue. Subject numbers allow comparison of individuals between stimuli.

**Figure S4.**
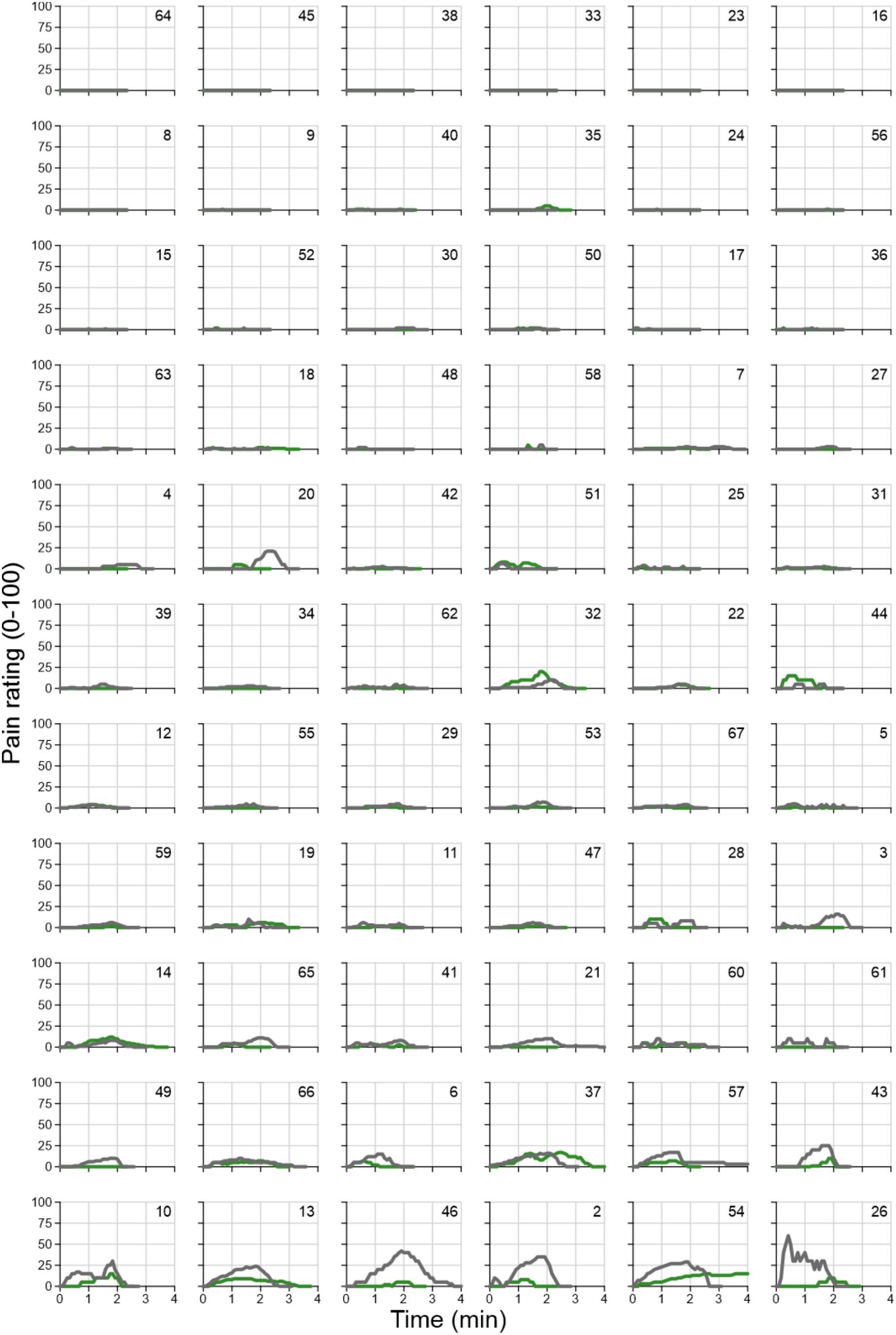
Raw data for acid-induced pain. Pain ratings separately for all subjects, sorted from lowest to highest Pain AUC of the control injection (and the suzetrigine injection in case of identical values). Control in grey, suzetrigine in green. Subject numbers allow comparison of individuals between stimuli.

**Figure S5.**
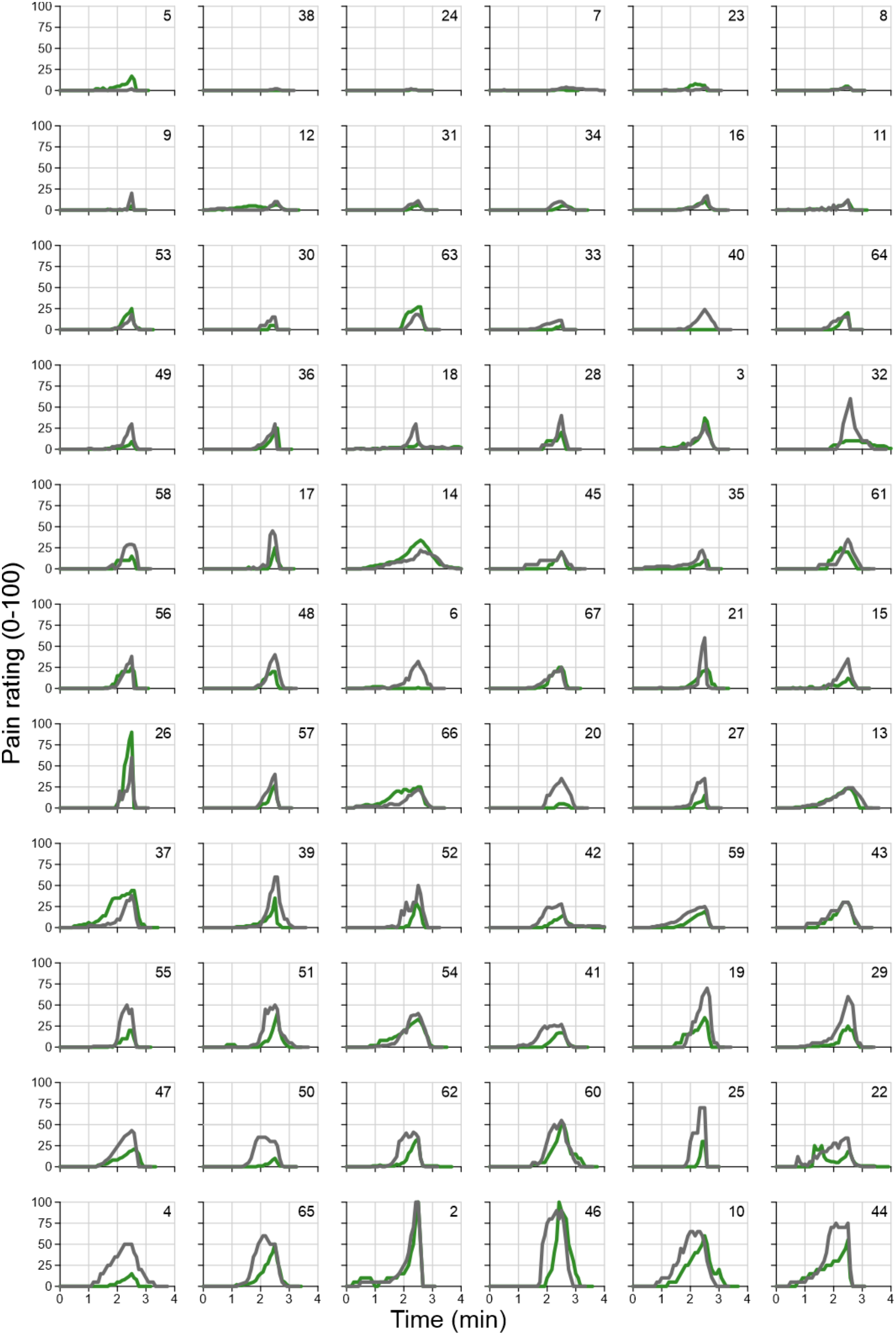
Raw data for heat-induced pain. Pain ratings separately for all subjects, sorted from lowest to highest Pain AUC of the control injection. Control in grey, suzetrigine in green. Subject numbers allow comparison of individuals between stimuli.

**Figure S6.**
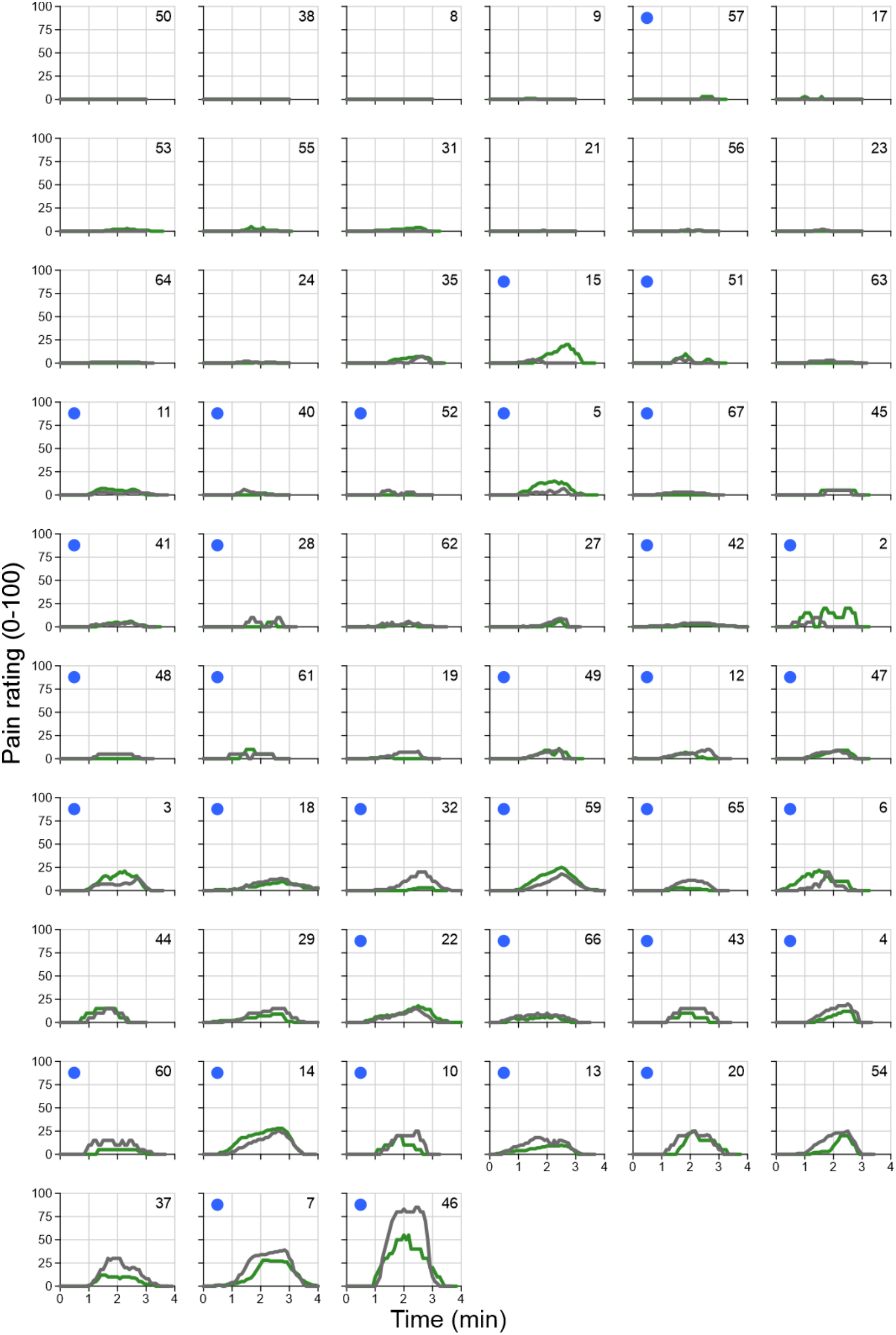
Raw data for cold-induced pain. Pain ratings separately for all subjects being tested for cold (N = 57), sorted from lowest to highest Pain AUC of the control injection (and the suzetrigine injection in case of identical values). Subjects considered for the primary analysis (N = 34, exceeding a rating of 10 in the familiarization) are marked by a blue dot. Control in grey, suzetrigine in green. Subject numbers allow comparison of individuals between stimuli.

## References

1. Waxman, S. G. Targeting a Peripheral Sodium Channel to Treat Pain. New England Journal of Medicine 389, 466–469 (2023).

2. Akopian, A. N., Sivilotti, L. & Wood, J. N. A tetrodotoxin-resistant voltage-gated sodium channel expressed by sensory neurons. Nature 379, 257–262 (1996).

3. Sangameswaran, L. et al. Structure and function of a novel voltage-gated, tetrodotoxin-resistant sodium channel specific to sensory neurons. J Biol Chem 271, 5953–5956 (1996).

4. Novakovic, S. D. et al. Distribution of the tetrodotoxin-resistant sodium channel PN3 in rat sensory neurons in normal and neuropathic conditions. J Neurosci 18, 2174–2187 (1998).

5. Renganathan, M., Cummins, T. R. & Waxman, S. G. Contribution of Na(v)1.8 sodium channels to action potential electrogenesis in DRG neurons. J Neurophysiol 86, 629–640 (2001).

6. Blair, N. T. & Bean, B. P. Roles of tetrodotoxin (TTX)-sensitive Na+ current, TTX-resistant Na+ current, and Ca2+ current in the action potentials of nociceptive sensory neurons. J Neurosci 22, 10277–10290 (2002).

7. Blair, N. T. & Bean, B. P. Role of tetrodotoxin-resistant Na+ current slow inactivation in adaptation of action potential firing in small-diameter dorsal root ganglion neurons. J Neurosci 23, 10338– 10350 (2003).

8. Han, C. et al. Human Na(v)1.8: enhanced persistent and ramp currents contribute to distinct firing properties of human DRG neurons. J Neurophysiol 113, 3172–3185 (2015).

9. Xue, Y., Chidiac, C., Herault, Y. & Gaveriaux-Ruff, C. Pain behavior in SCN9A (Nav1.7) and SCN10A (Nav1.8) mutant rodent models. Neurosci Lett 753, 135844 (2021).

10. Laird, J. M. A., Souslova, V., Wood, J. N. & Cervero, F. Deficits in visceral pain and referred hyperalgesia in Nav1.8 (SNS/PN3)-null mice. J Neurosci 22, 8352–8356 (2002).

11. Matthews, E. A., Wood, J. N. & Dickenson, A. H. Na(v) 1.8-null mice show stimulus-dependent deficits in spinal neuronal activity. Mol Pain 2, 5 (2006).

12. Jones, J. et al. Selective Inhibition of NaV1.8 with VX-548 for Acute Pain. New England Journal of Medicine 389, 393–405 (2023).

13. Bertoch, T. et al. Suzetrigine, a Nonopioid Na V 1.8 Inhibitor for Treatment of Moderate-to-severe Acute Pain: Two Phase 3 Randomized Clinical Trials. Anesthesiology 142, 1085–1099 (2025).

14. Heber, S. et al. A Human TRPA1-Specific Pain Model. J Neurosci 39, 3845–3855 (2019).

15. Resch, F. J. et al. RAGE mediates LPS-induced inflammatory pain in human skin - a double-blind, randomised, placebo-controlled full crossover study. Nat Commun 17, 10461 (2026).

16. Resch, F. J. et al. Human cold pain: a randomized crossover trial. Pain 166, 1406–1417 (2025).

17. Heber, S. et al. Human heat sensation: A randomized crossover trial. Sci Adv 10, eado3498 (2024).

18. Bretag, A. H. Synthetic interstitial fluid for isolated mammalian tissue. Life Sci 8, 319–329 (1969).

19. Quesada, C. et al. Human surrogate models of central sensitization: A critical review and practical guide. Eur J Pain 25, 1389–1428 (2021).

20. Smart, D. et al. The endogenous lipid anandamide is a full agonist at the human vanilloid receptor (hVR1). Br J Pharmacol 129, 227–230 (2000).

21. Chevrier, P., Vijayaragavan, K. & Chahine, M. Differential modulation of Nav1.7 and Nav1.8 peripheral nerve sodium channels by the local anesthetic lidocaine. Br J Pharmacol 142, 576–584 (2004).

22. Niimi, Y., Gomez-Tames, J., Wasaka, T. & Hirata, A. Selective stimulation of nociceptive small fibers during intraepidermal electrical stimulation: Experiment and computational analysis. Front Neurosci 16, 1045942 (2022).

23. Garagnani, M., Schweinhardt, P., Tobler, P. N. & Alós-Ferrer, C. Improving Numerical Measures of Human Feelings: The Case of Pain. 2025.03.05.25323444 Preprint at 10.1101/2025.03.05.25323444 (2025).

24. Pfau, D. B. et al. Mechanical detection and pain thresholds: comparability of devices using stepped and ramped stimuli. Pain Rep 5, e865 (2020).

25. Stewart, R. G. et al. Modulation of human dorsal root ganglion neuron firing by the Nav1.8 inhibitor suzetrigine. Proc Natl Acad Sci U S A 122, e2503570122 (2025).

26. Shiers, S., Klein, R. M. & Price, T. J. Quantitative differences in neuronal subpopulations between mouse and human dorsal root ganglia demonstrated with RNAscope in situ hybridization. Pain 161, 2410–2424 (2020).

27. Bhuiyan, S. A. et al. A Reference Atlas of the Human Dorsal Root Ganglion. Preprint at 10.1101/2025.11.05.686654 (2025).

28. Zhang, X., Priest, B. T., Belfer, I. & Gold, M. S. Voltage-gated Na+ currents in human dorsal root ganglion neurons. Elife 6, e23235 (2017).

29. Nagi, S. S. et al. An ultrafast system for signaling mechanical pain in human skin. Sci Adv 5, eaaw1297 (2019).

30. Payne, C. E. et al. A novel selective and orally bioavailable Nav 1.8 channel blocker, PF-01247324, attenuates nociception and sensory neuron excitability. Br J Pharmacol 172, 2654–2670 (2015).

31. Nordin, M. Low-threshold mechanoreceptive and nociceptive units with unmyelinated (C) fibres in the human supraorbital nerve. J Physiol 426, 229–240 (1990).

32. Abrahamsen, B. et al. The cell and molecular basis of mechanical, cold, and inflammatory pain. Science 321, 702–705 (2008).

33. Schwarz, M. G., Namer, B., Reeh, P. W. & Fischer, M. J. M. TRPA1 and TRPV1 Antagonists Do Not Inhibit Human Acidosis-Induced Pain. J Pain 18, 526–534 (2017).

34. Liang, W. et al. Single-molecule electrophysiology with cell-derived nanovesicle reveals ligand-binding dynamics at human voltage-gated sodium channels. Progress in Natural Science: Materials International 36, 1229–1238 (2026).

35. Yarnitsky, D., Simone, D. A., Dotson, R. M., Cline, M. A. & Ochoa, J. L. Single C nociceptor responses and psychophysical parameters of evoked pain: effect of rate of rise of heat stimuli in humans. J Physiol 450, 581–592 (1992).

36. Minett, M. S. et al. Distinct Nav1.7-dependent pain sensations require different sets of sensory and sympathetic neurons. Nat Commun 3, 791 (2012).

37. Zimmermann, K. et al. Sensory neuron sodium channel Nav1.8 is essential for pain at low temperatures. Nature 447, 855–858 (2007).

38. Luiz, A. P. et al. Cold sensing by NaV1.8-positive and NaV1.8-negative sensory neurons. Proc Natl Acad Sci U S A 116, 3811–3816 (2019).

39. Campero, M., Serra, J. & Ochoa, J. L. C-polymodal nociceptors activated by noxious low temperature in human skin. J Physiol 497 ( Pt 2), 565–572 (1996).

40. Hijma, H. J., van Brummelen, E. M. J., Siebenga, P. S. & Groeneveld, G. J. A phase I, randomized, double-blind, placebo-controlled, single-and multiple dose escalation study evaluating the safety, pharmacokinetics and pharmacodynamics of VX-128, a highly selective Nav 1.8 inhibitor, in healthy adults. Clin Transl Sci 15, 981–993 (2022).

41. Jo, S., Zhang, H.-X. B. & Bean, B. P. Use-Dependent Relief of Inhibition of Nav1.8 Channels by A-887826. Mol Pharmacol 103, 221–229 (2023).

42. Singla, N. et al. Phase 2b Trial of a NaV1.8 Inhibitor for Acute Pain. N Engl J Med 395, 454–464 (2026).

43. Quasthoff, S., Grosskreutz, J., Schröder, J. M., Schneider, U. & Grafe, P. Calcium potentials and tetrodotoxin-resistant sodium potentials in unmyelinated C fibres of biopsied human sural nerve. Neuroscience 69, 955–965 (1995).

